# Beyond stability: gray-level referencing shapes radiomic comparability and generalizability

**DOI:** 10.64898/2026.11.30.26369260

**Authors:** Jia Chen, Chao Huang, Qian Zhou, Yijun Liu, Manpeng Lin, Jie Wang, Xianglan Zhou, Wenjing Peng, Kun Chen, Yingwang Nie, Xiaofan Ding, Lei Shi

## Abstract

**Background:** Limited generalizability hinders the clinical translation of radiomics. Existing efforts have mainly focused on feature stability, largely overlooking how gray-level referencing affects between-lesion semantic comparability and exteranl predictive performance.

**Methods:** Region-of-interest (ROI)-relative discretization (RRD, indexing from each lesion’s lowest occupied gray-level bin) and common-reference discretization (CRD, using a shared lower reference across lesions) were compared through four analyses. Four analyses compared RRD and CRD: (1) a reporting audit of 262 multicenter lung CT radiomics studies; (2) mathematical analyses and three controlled perturbation experiments in 871 LIDC-IDRI nodules; (3) inter-reader assessment in 538 LIDC-IDRI nodules using identical four-reader intersection regions, and test–retest assessment in 32 RIDER patients across six reconstruction settings; and (4) attenuation association analysis in the training cohort and strategy-specific XGBoost modeling across five surgical cohorts (3,980 patients; 2,213 training, 949 internal test and 818 across four external cohorts). We compared feature selection, perturbation-based prediction stability, and external AUCs and Brier scores.

**Results:** None of the 262 studies explicitly reported a common lower reference. We identified 24 mathematically characterized index-sensitive features whose responses to uniform HU shifts were masked by RRD. RRD also showed greater sensitivity to minimum-intensity perturbations (all FDR-corrected *P* < 0.001), whereas CRD showed stronger associations with absolute attenuation descriptors across lesions. CRD eliminated the reference-dependent component of inter-reader variability (ICC = 1.00 for all 336 feature–channel combinations) under the controlled four-reader intersection-region design and yielded higher test–retest concordance in 1,602 of 2,016 comparisons (79.5%). Final models shared only three of 29 unique features under two strategies. Despite lower RVC-induced prediction variability under RRD (SD, 0.073 versus 0.083), CRD achieved higher AUCs across all four external cohorts (absolute gains, 0.043–0.092; FDR-corrected *P* < 0.05 in one cohort) and significantly lower Brier scores in three.

**Conclusions:** Gray-level referencing influences radiomic feature reproducibility, attenuation-related comparability, and downstream predictive performance. The contrasting findings for prediction stability and external discrimination highlight between-lesion semantic comparability as a distinct consideration alongside measurement robustness when developing transferable quantitative imaging biomarkers.

## Introduction

Radiomic features have been widely recognized as promising imaging biomarkers of disease-related phenotypes, with applications in diagnosis, pathological characterization, prognosis, and treatment-response prediction. However, the clinical translation remains constrained by limited generalizability across institutions and external validation cohorts, with independently tested models often showing substantial performance degradation^1,2^. Efforts to improve radiomic reliability have largely focused on feature stability under variations in image acquisition, reconstruction, segmentation^3–5^. Yet such within-lesion stability does not guarantee consistent quantitative meaning across lesions. One largely overlooked determinant of this between-lesion semantic comparability is the gray-level reference used during image discretization.

Gray-level discretization is a fundamental step in radiomic texture calculation, transforming continuous image intensities into discrete gray-level indices from which texture matrices are constructed^6^. For fixed-bin-size (FBS) discretization, the Image Biomarker Standardization Initiative (IBSI) specifies both a bin width and a minimum intensity reference for calibrated images, such as CT, and strongly recommends using a shared reference across samples, defined by the lower bound of a prespecified intensity re-segmentation range^7,8^. These parameters serve distinct purposes: bin width determines the spacing of gray levels, whereas the reference determines their alignment with the intensity scale. In PyRadiomics, gray-level indices are assigned relative to each region of interest (ROI)’s lowest occupied intensity bin rather than a common reference across lesions, resulting in ROI-dependent indexing^9,10^. Consequently, the same intensity value may be assigned different gray-level indices across lesions.

Conceptually, ROI-dependent indexing may have two distinct consequences for radiomic features. For texture features that depend on absolute gray-level indices, this approach may obscure differences in image intensity across lesions, compromising between-lesion semantic comparability. Moreover, small changes in the lowest occupied intensity bin may shift the indexing origin, altering the indices of otherwise unchanged voxels and introducing reference-dependent feature instability. Together, these effects may influence downstream feature selection, model stability and generalizability.

However, whether and to what extent these theoretical effects translate into measurable differences in radiomic feature comparability, reproducibility, and downstream predictive performance remains unclear. Lung nodules on CT provide a clinically relevant setting to investigate these effects, given the calibrated intensity scale and diverse attenuation characteristics of pulmonary nodules. We therefore combined a methodological literature review, controlled mechanistic experiments, reproducibility assessments, and multicenter lung CT validation to investigate how the discretization reference affects radiomic feature stability, between-lesion semantic comparability, and the generalizability of downstream predictive radiomic models.

## Methods

### Study Design and Data Sources

This retrospective multicenter study used lung CT radiomics as a clinical setting to investigate how gray-level referencing affects between-lesion semantic comparability, feature reproducibility, and downstream predictive modeling. The study followed four sequential analytical stages (Fig. 1). First, a literature review assessed the reporting of discretization references in published multicenter studies. Second, mathematical analyses and controlled experiments investigated the mechanisms underlying reference-dependent feature variation and intensity representation. Third, inter-reader reproducibility and test-retest repeatability were assessed to quantify the effects of these mechanisms on measurement reliability.

**Fig. 1.**
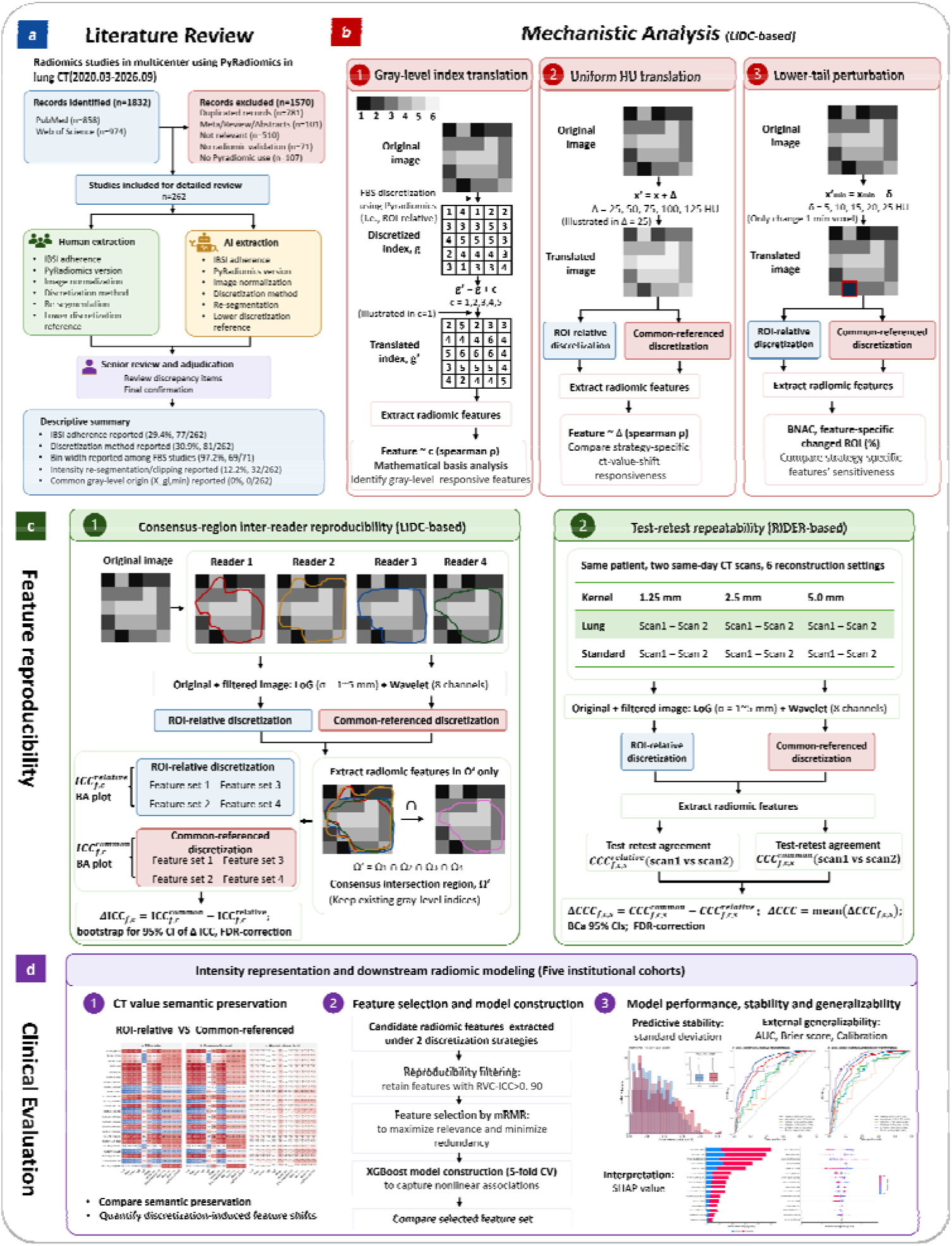
Overview of the study design. The study comprised four sequential analytical stages. **a, Literature review:** Assessment of methodological reporting practices in multicentre CT radiomics studies, focusing on image preprocessing and gray-level discretization. **b, Mechanistic analysis:** Three controlled experiments investigated the effects of discretization referencing on radiomic features: (1) gray-level index translation to identify index-sensitive features and their mathematical dependencies; (2) uniform HU translation to compare feature responses between discretization strategies; and (3) lower-tail perturbation to assess sensitivity to changes in minimum voxel attenuation. **c, Feature reproducibility:** Inter-reader reproducibility was evaluated using LIDC-IDRI, with reader-specific discretization applied to full ROIs and feature extraction restricted to their common intersection to isolate reference-dependent variability. Test–retest repeatability was assessed using RIDER Lung CT across six reconstruction settings. **d, Clinical evaluation:** Attenuation-related semantic comparability was assessed in the ZJCH training cohort, followed by feature selection and model development, evaluation of prediction stability in the internal test cohort, and assessment of model generalizability across four independent external cohorts. ROI, region of interest; HU, Hounsfield unit; LIDC-IDRI, Lung Image Database Consortium and Image Database Resource Initiative; RIDER, Reference Image Database to Evaluate Therapy Response; BNAC, baseline-normalized absolute change; ICC, intraclass correlation coefficient; CCC, Lin’s concordance correlation coefficient; BA, Bland–Altman; RVC, rotation, volume adaptation, and contour randomization; mRMR, minimum redundancy maximum relevance.

Finally, we evaluated between-lesion attenuation-related associations in the Zhejiang Cancer Hospital (ZJCH) training cohort, followed by multicenter radiomic modeling to examine the implications of discretization referencing for feature selection, prediction stability, and external generalizability.

Seven CT datasets served distinct analytical purposes (Fig. 2). The Lung Image Database Consortium and Image Database Resource Initiative (LIDC-IDRI; 1,018 CT scans from 1,010 patients)^11,12^ supported mechanistic and inter-reader analyses. The Reference Image Database to Evaluate Therapy Response Lung CT dataset (RIDER Lung CT, version 3; 32 patients)^13,14^ supported test–retest analysis using same-day repeat scans reconstructed at three slice thicknesses (1.25, 2.5 and 5 mm) and with two kernels (lung and standard). Given the marked imbalance between benign and malignant nodules in the surgical population, benign cases were first assembled, followed by malignant cases sampled at a targeted benign-to-malignant ratio of 1:3 to ensure sufficient benign samples for model development. After eligibility screening, the ZJCH cohort comprised 3,162 patients, who were randomly divided into training (n = 2,213) and internal test (n = 949) sets in a 7:3 ratio, stratified by nodule malignancy status. Four independent external validation cohorts comprised 818 patients in total: First Affiliated Hospital of Wenzhou Medical University (FAHWMU), Tongde Hospital of Zhejiang Province (TDHZJ), Hangzhou Hospital of Traditional Chinese Medicine (HZTCMH) and Zhejiang Provincial Hospital of Traditional Chinese Medicine (ZJTCMH). Detailed eligibility criteria, cohort assembly, and outcome definitions are detailed in the Supplementary Methods. The relevant institutional review boards approved the study protocols (IRB-2025-549 and IRB-2026-776). Data handling complied with institutional regulations and applicable governance procedures.

**Fig. 2.**
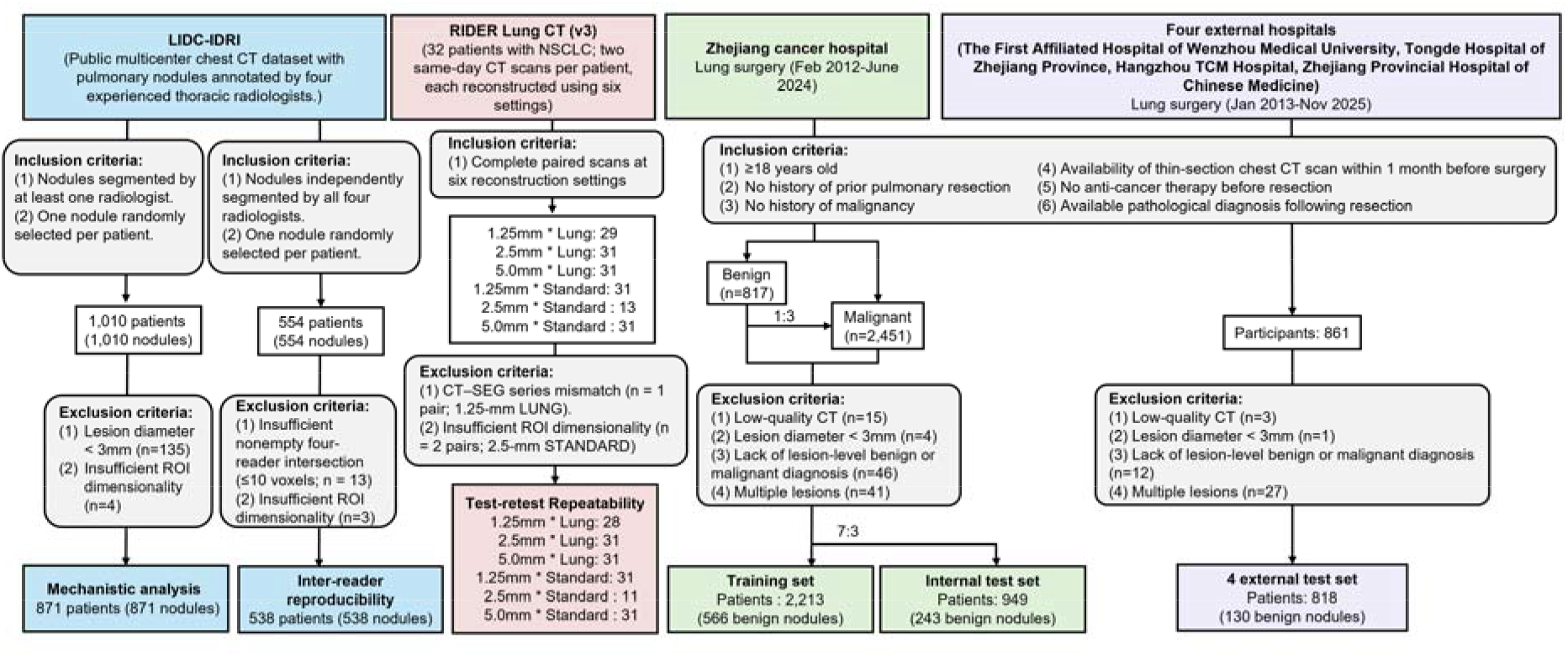
Dataset selection and cohort allocation. Flow diagram showing the inclusion and exclusion criteria, cohort assembly and analytical allocation of two publicly available CT datasets and five institutional cohorts. LIDC-IDRI, Lung Image Database Consortium and Image Database Resource Initiative; RIDER, Reference Image Database to Evaluate Therapy Response; ROI, region of interest.

### Literature Review

A literature review was conducted using PubMed/MEDLINE and Web of Science to assess methodological reporting in multicenter lung CT radiomics studies published between 10 March 2020 and 30 September 2026, with the start date corresponding to the online publication of the IBSI standardization guidelines^7^ (Fig. 1a). Eligible studies were required to involve (1) lung cancer or pulmonary nodules, (2) CT-based radiomics, and (3) multicenter data with independent external validation. Reviews, meta-analyses, conference abstracts, deep learning-only or PET-CT only or other unrelevant studies, and studies without externally validated radiomics models or confirmed PyRadiomics use were excluded.

Methodological details were independently extracted by junior reviewers (LYJ, LMP, and WJ) and Codex (GPT-6 Sol; OpenAI), including PyRadiomics version, image preprocessing, intensity re-segmentation, discretization method, bin width/count, lower discretization reference, feature normalization, and reported IBSI adherence. Discrepancies were adjudicated by a senior reviewer (HC). Unspecified methods were classified as not reported; common-referenced discretization was considered adequately documented only when an explicit shared lower reference for all samples or equivalent intenstiy-to-gray-level mapping was provided. Detailed search strategies, study-level data, extraction audit trails, and summary statistics are provided in Appendix E1.

### CT Image Processing, Discretization, and Feature Extraction

For the five institutional cohorts, preoperative noncontrast thin-section chest CT images were analyzed. An AI-assisted system (Dr. Wise, version 2.0.0.1; Deepwise)^15–17^ generated pulmonary nodule contours, which thoracic radiologists reviewed and corrected when necessary. For LIDC-IDRI, publicly available thoracic radiologist annotations were used. Controlled experiments used one fixed lesion mask per nodule, whereas inter-reader analysis retained each reader’s annotation. For RIDER Lung CT, the released segmentation objects corresponding to the repeat scans and reconstruction settings were used.

CT images were resampled to 1-mm isotropic voxel spacing using B-spline interpolation, with nearest-neighbor interpolation for segmentation masks. Voxels outside the prespecified CT attenuation range (−1000 to 400 HU)^18^ were masked by intensity resegmentation. Using a bin width of 25 HU, two FBS discretization strategies were compared: ROI-relative discretization (RRD), as implemented in PyRadiomics, in which occupied bins are indexed from the lowest occupied bin in each lesion (Supplementary Fig. S1a), and common-reference discretization (CRD), in which a shared lower reference is applied across lesions within each image channel (Supplementary Fig. S1b). For original CT images, the common-reference strategy fixed the lower discretization reference at −1000 HU, while for filtered images, channel-specific common-reference anchors were determined through percentile-based calibration of the ZJCH training cohort to limit the influence of extreme values. The resulting calibration parameters were fixed and applied consistently across all validation cohorts (Supplementary Methods).

Radiomic features were extracted with PyRadiomics (version 3.0.1) from original CT images, five Laplacian-of-Gaussian (LoG) images (σ = 1–5 mm), and eight wavelet subbands. Feature classes included first-order statistics, three-dimensional shape, gray-level co-occurrence matrix (GLCM), gray-level run-length matrix (GLRLM), gray-level size-zone matrix (GLSZM), gray-level dependence matrix (GLDM), and neighboring gray-tone difference matrix (NGTDM) features. A total of 1,050 texture features were extracted across 14 image channels, with 75 features per channel (24 GLCM, 16 GLSZM, 16 GLRLM, 14 GLDM and 5 NGTDM features), while 18 first-order features and 14 shape features were extracted from original CT images, giving 1,082 features per strategy. Other extraction settings were identical between strategies.

### Mechanistic Assessment of Discretization Effects

Using fixed LIDC-IDRI lesion masks, we performed three controlled experiments (Fig. 1b). First, we added integer offsets of 1–5 to discretized gray-level indices while preserving their spatial arrangement to identify features sensitive to index translation. Their mathematical definitions were further examined to elucidate the underlying dependence on absolute gray-level indices. Second, all voxel intensities within each ROI were uniformly shifted by 25, 50, 75, 100 or 125 HU before discretization to determine whether the two strategies reproduced the response patterns observed in the first experiment. Third, the intensity of the minimum-intensity voxel in each ROI was reduced by 5–25 HU to compare feature sensitivity to lower-tail perturbations between strategies.

### Inter-reader Reproducibility and Test–Retest Repeatability

Inter-reader reproducibility was assessed in LIDC-IDRI nodules independently delineated by four radiologists (Fig. 1c). Discretization was applied using each reader’s full ROI. Features were then extracted from the intersection of the four masks while retaining the indices established from each full ROI. The final voxel set and spatial boundaries were therefore identical across readers, isolating the component of variability attributable to segmentation-dependent discretization.

Test–retest repeatability was evaluated in RIDER Lung CT using paired same-day scans reconstructed at three slice thicknesses (1.25, 2.5 and 5 mm) and with two kernels (lung and standard), yielding six reconstruction settings (Fig. 1c). Each scan was processed independently with its corresponding segmentation. Both discretization strategies used otherwise identical extraction settings. Features were compared between paired scans within each reconstruction setting.

### Intensity Representation and Downstream Radiomic Modeling

To explore attenuation-related semantic comparability across lesions, we assessed associations between mechanistically identified index-sensitive radiomic features and first-order intensity descriptors in the ZJCH training cohort, including the 10th percentile (P10), mean, 90th percentile (P90) and range, as well as exploratory lesion volume measures, under both discretization strategies.

We next investigated whether discretization-dependent differences in feature representation and reproducibility extended to downstream predictive modeling. Separate prediction models were developed for each discretization strategy. Feature stability was assessed in the development cohort using 30 image perturbations per lesion under a rotation, volume adaptation and contour randomization (RVC) framework^19^. The perturbations comprised six rotation angles (−10°, −6°, −2°, 2°, 6° and 10°) and five target mask-volume changes (−20%, −10%, 0%, 10% and 20%), yielding 30 combinations, each followed by supervoxel-based random contour adjustments. Perturbed images and masks were processed using the same radiomic extraction pipeline as the original data. Features with an intraclass correlation coefficient (ICC) lower 95% confidence bound greater than 0.90^19,20^ in ZJCH training set were retained. Minimum redundancy maximum relevance (mRMR) selected informative, nonredundant features. Separate extreme gradient boosting (XGBoost) models were developed with feature selection and hyperparameter optimization within fivefold cross-validation (CV). Final models were fitted in the training set, and all preprocessing and model settings were fixed before validation.

We compared features retained by the two modeling pipelines. Prediction stability was evaluated in the independent internal test cohort using 30 RVC perturbations per lesion and repeated predictions from fixed models. Model performance was then evaluated in four independent external cohorts (Fig. 1d).

### Statistical Analysis

Continuous variables were summarized as mean ± standard deviation or median (interquartile range), as appropriate; categorical variables were summarized as counts and percentages.

In the mechanistic experiments, Spearman rank correlation coefficients (ρ) assessed associations of radiomic features with incremental gray-level index offsets and uniform HU shifts. Feature susceptibility to lower-tail intensity perturbations was quantified using the baseline-normalized absolute change (BNAC): 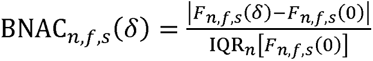, where *F_n,f,s_* (δ) and *F_n,f,s_* (0) denote the feature values for ROI (n), feature (f), and discretization strategy (s), with and without perturbation (δ), respectively. The denominator is the baseline interquartile range (IQR) across ROIs for each feature and strategy, expressing changes relative to baseline between-ROI variability. BNAC distributions were compared between strategies at each perturbation level (5–25 HU) using two-sided paired Wilcoxon signed-rank tests. ROIs with a mean BNAC exceeding 0.05 across the five perturbation levels were classified as changed, with thresholds of 0.01 and 0.10 examined in sensitivity analyses. Changed-ROI proportions were compared using two-sided exact McNemar tests.

Inter-reader reproducibility was assessed using the one-way random-effects, single-measure ICC [ICC(1,1)] for the 24 mechanistically identified features across 14 image channels. Extended Bland–Altman (BA) plots displayed the four-reader within-lesion standard deviation (SD) against the corresponding mean, with an upper 95% variability limit, to assess the magnitude and pattern of measurement variability^21^. Test–retest repeatability was assessed using Lin’s concordance correlation coefficient (CCC) for the same features and channels, separately for six reconstruction settings. For feature f, image channel c, and reconstruction setting s, between-strategy differences were defined as 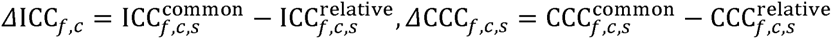 Feature-level inference used 1,000 paired patient-level bootstrap resamples, 95% confidence intervals (CIs), and two-sided *P* values from centered bootstrap distributions. To quantify the overall difference in test–retest repeatability, the equally weighted mean was calculated as 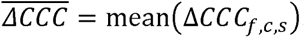. Estimates were obtained overall and by reconstruction setting for the prespecified gray-level responsive features and, exploratorily, all 75 texture features. Inference used 10,000 paired patient-level bootstrap resamples, bias-corrected and accelerated (BCa) 95% CIs with jackknife acceleration^22^, and one-sided centered studentized-bootstrap tests of 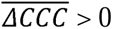 using patient-level influence-function standard errors.

Associations between index-sensitive features and attenuation intensity descriptors were quantified using Spearman ρ. Feature stability under RVC perturbations was assessed using ICCs and 95% CIs. Prediction stability was the within-patient SD of predicted probabilities across 30 perturbations. Discrimination was assessed by the area under the receiver operating characteristic curve (ROC-AUC); calibration by calibration intercepts and slopes; and overall predictive accuracy by the Brier score and log loss.

Between-strategy performance differences were assessed using paired DeLong tests or paired t-tests, as appropriate. SHapley Additive exPlanations (SHAP) were used to examine feature contributions to model predictions.

For multiple comparisons, *P* values were adjusted using the Benjamini–Hochberg false discovery rate (FDR) procedure. Analyses were performed using Python 3.10 and R version 4.4.2 (R Foundation for Statistical Computing, Vienna, Austria).

### Results Literature Review

Among 262 eligible multicenter lung CT radiomics studies using PyRadiomics, none explicitly reported a common lower discretization reference, including the 71 studies reporting FBS discretization. Only 77 (29.4%) reported adherence to IBSI guidelines, and 81 (30.9%) specified the discretization method (Appendix E1). Image-intensity preprocessing was reported in 82 studies (31.3%), including z-score normalization (n = 29), min–max scaling (n = 4), and other or unspecified methods. Only five studies reported ROI-level voxel selection procedures, including intensity re-segmentation (n = 4) and voxel exclusion (n = 1).

### Mechanistic Analysis

#### Feature sensitivity to gray-level index translation

To identify features sensitive to gray-level index translation, uniform offsets (c = 1–5) were applied to discretized images while preserving their spatial arrangement and pairwise gray-level differences.

Overall, 24 texture features exhibited perfect monotonic associations with the applied offsets (all |Spearman ρ| = 1), comprising 18 gray-level-emphasis features (six each from GLDM, GLRLM, and GLSZM), five GLCM features (Autocorrelation [Autocor], Joint Average [JA], Sum Average [SA], Inverse Difference Normalized [IDN], and Inverse Difference Moment Normalized [IDMN]), and, notably, NGTDM Busyness (Fig. 3a). As expected, all first-order features remained unchanged because the original HU intensities were unaltered.

**Fig. 3.**
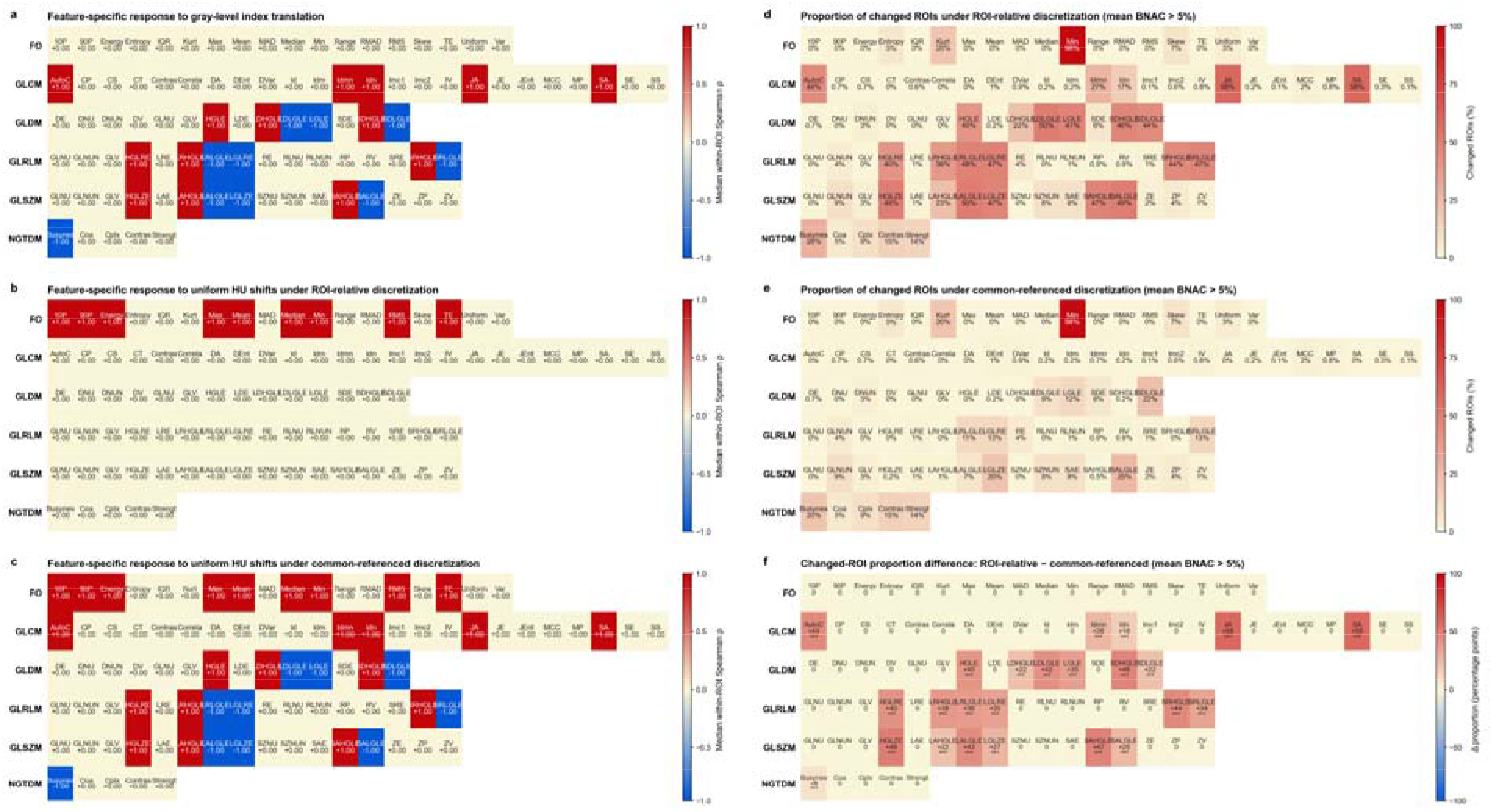
Mechanistic effects of discretization reference on CT radiomic features. **a,** Feature-specific responses to gray-level index translation, showing median within-ROI Spearman correlation coefficients (ρ) across integer offsets of 1–5. **b,c,** Feature-specific responses to uniform HU shifts (25–125 HU) under ROI-relative (b) and common-reference (c) discretization. **d,e,** Proportions of changed ROIs under ROI-relative (d) and common-reference (e) discretization, defined by a mean baseline-normalized absolute change (BNAC) greater than 5% across five lower-tail perturbation levels (5–25 HU). **f,** Between-strategy differences in changed-ROI proportions, calculated as ROI-relative minus common-reference discretization (percentage points). FO, first-order; GLCM, gray-level co-occurrence matrix; GLDM, gray-level dependence matrix; GLRLM, gray-level run-length matrix; GLSZM, gray-level size-zone matrix; NGTDM, neighboring gray-tone difference matrix; ROI, region of interest; HU, Hounsfield unit; BNAC, baseline-normalized absolute change.

Examination of their mathematical definitions revealed distinct sources of gray-level dependence (Table 1). All 18 gray-level-emphasis features incorporated quadratic weighting by the gray-level index (i² or 1/i²), rendering them sensitive to index translation despite unchanged spatial arrangement. Among GLCM features, Autocor, JA, and SA depended directly on absolute gray-level indices through ij, i, and i + j, respectively, whereas IDN and IDMN were affected by the translation-dependent normalization factor Ng (the maximum occupied gray-level index in the PyRadiomics implementation). Although NGTDM characterizes gray-level differences between voxels and their neighborhoods, Busyness remained sensitive to index translation because its denominator contains probability-weighted gray-level terms (|ip<sub>i</sub> − jp<sub>j</sub> |). These findings establish that the numerical values of these features depend not only on spatial gray-level patterns but also on the indexing reference. Feature-specific response curves and mathematical definitions are provided in Supplementary Fig. S2 and Supplementary Table S1, respectively.

**Table 1.**
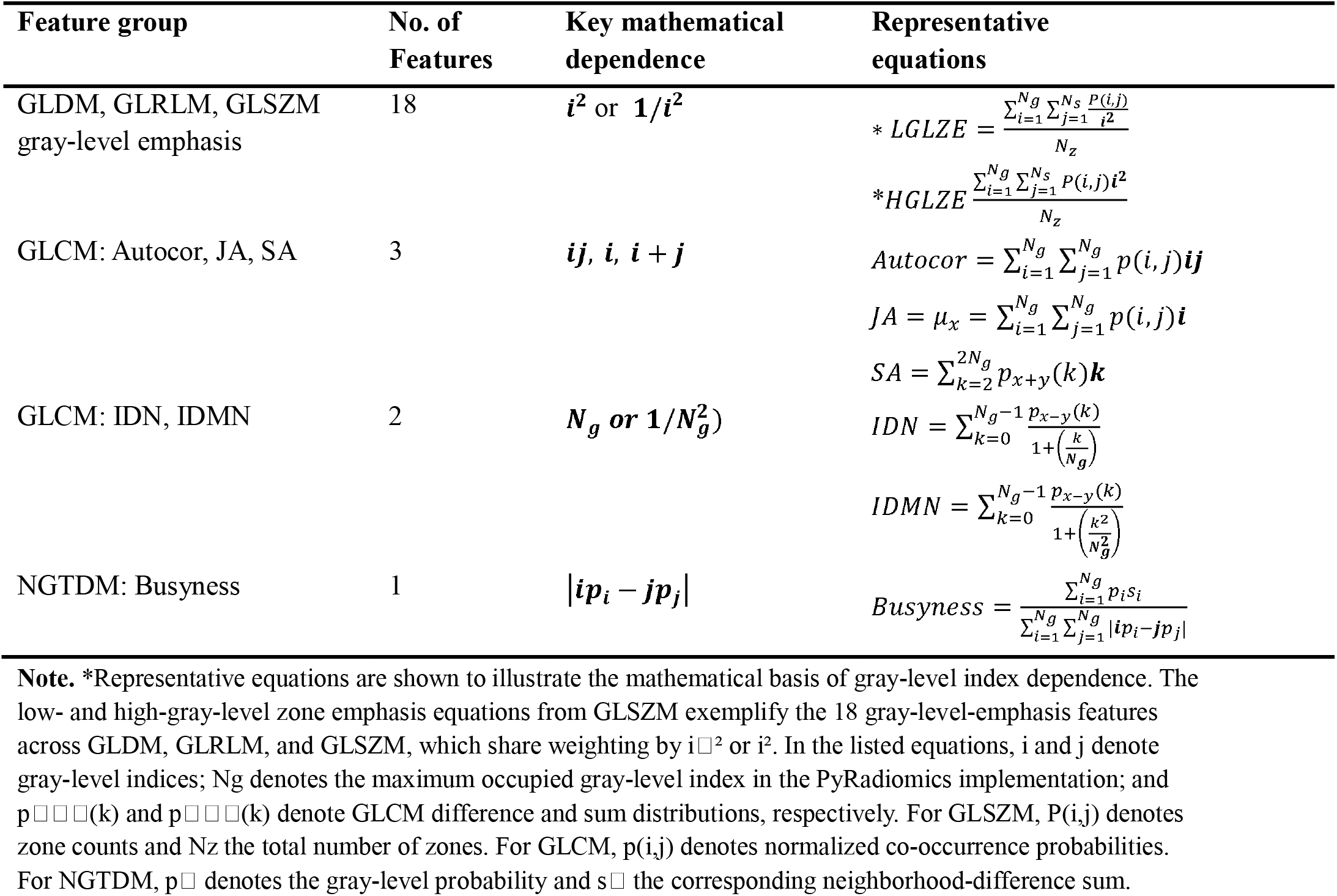
Mathematical basis of gray-level index dependence in 24 radiomic texture features.

| **Feature group** | **No. of Features** | **Key mathematical dependence** | **Representative equations** |
|---|---|---|---|
| GLDM, GLRLM, GLSZM gray-level emphasis | 18 | ***i*<sup>2</sup>** or **1/*i*<sup>2</sup>** | $* LGLZE = \frac{\sum_{i=1}^{N_g} \sum_{j=1}^{N_s} \frac{P(i,j)}{\boldsymbol{i}^{\boldsymbol{2}}}}{N_z}$<br>\*$HGLZE \frac{\sum_{i=1}^{N_g} \sum_{j=1}^{N_s} P(i,j)\boldsymbol{i}^{\boldsymbol{2}}}{N_z}$ |
| GLCM: Autocor, JA, SA | 3 | ***ij***, ***i***, ***i* + *j*** | $Autocor = \sum_{i=1}^{N_g} \sum_{j=1}^{N_g} p(i,j)\boldsymbol{ij}$<br>$JA = \mu_x = \sum_{i=1}^{N_g} \sum_{j=1}^{N_g} p(i,j)\boldsymbol{i}$<br>$SA = \sum_{k=2}^{2N_g} p_{x+y}(k)\boldsymbol{k}$ |
| GLCM: IDN, IDMN | 2 | ***N<sub>g</sub> or* 1/*N*<sub>*g*</sub><sup>2</sup>**) | $IDN = \sum_{k=0}^{N_g-1} \frac{p_{x-y}(k)}{1+\left(\frac{k}{\boldsymbol{N_g}}\right)}$<br>$IDMN = \sum_{k=0}^{N_g-1} \frac{p_{x-y}(k)}{1+\left(\frac{k^2}{\boldsymbol{N_g^2}}\right)}$ |
| NGTDM: Busyness | 1 | **\|*ip<sub>i</sub>* − *jp<sub>j</sub>*\|** | $Busyness = \frac{\sum_{i=1}^{N_g} p_i s_i}{\sum_{i=1}^{N_g} \sum_{j=1}^{N_g} \|\boldsymbol{i}p_i - \boldsymbol{j}p_j\|}$ |

**Note.** \*Representative equations are shown to illustrate the mathematical basis of gray-level index dependence. The low- and high-gray-level zone emphasis equations from GLSZM exemplify the 18 gray-level-emphasis features across GLDM, GLRLM, and GLSZM, which share weighting by i<sup>−2</sup> or i<sup>2</sup>. In the listed equations, i and j denote gray-level indices; Ng denotes the maximum occupied gray-level index in the PyRadiomics implementation; and p□□□(k) and p□□□(k) denote GLCM difference and sum distributions, respectively. For GLSZM, P(i,j) denotes zone counts and Nz the total number of zones. For GLCM, p(i,j) denotes normalized co-occurrence probabilities. For NGTDM, p<sub>i</sub> denotes the gray-level probability and s<sub>i</sub> the corresponding neighborhood-difference sum.

### Feature response to uniform intensity shifts

Uniform intensity shifts (ΔHU = 25–125 HU, in 25-HU increments) were applied to the original LIDC CT images while preserving spatial relationships, local intensity differences, and lesion geometry. All 24 index-sensitive features remained unchanged under RRD (Fig. 3b), whereas CRD reproduced the monotonic responses observed with direct gray-level index translation (all |Spearman ρ| = 1; Fig. 3c).

These findings demonstrate that ROI-relative indexing can mask the responses of index-sensitive texture features to uniform changes in absolute image intensity.

Under both discretization strategies, nine of the 18 first-order features remained invariant, including measures of dispersion (Variance, Range, Interquartile Range, Mean Absolute Deviation, and Robust Mean Absolute Deviation), distribution shape (Kurtosis and Skewness), and histogram probabilities (Entropy and Uniformity). Six location statistics of the histogram (Minimum, 10th Percentile, Median, Mean, 90th Percentile, and Maximum) increased by exactly ΔHU, whereas Root Mean Squared, Energy, and Total Energy changed owing to their dependence on squared voxel intensities (detailed feature-specific formula see Supplementary Table S1). Feature-specific response curves are provided in Supplementary Fig. S2.

### Feature sensitivity to lower-tail intensity perturbations

To assess sensitivity to changes in the ROI minimum intensity, a single minimum-intensity voxel per ROI was reduced by δ = 5–25 HU in 5-HU increments. Across the five perturbation levels, the mean proportion of ROIs exceeding the prespecified BNAC threshold (5%) ranged from 23% to 58% (Fig. 3d) for the 24 gray-level-responsive features under RRD, compared with 0%–25% (Fig. 3e) under CRD. Between-strategy differences in the proportions of changed ROIs were statistically significant (Fig. 3f), with broadly consistent patterns observed at BNAC thresholds of 1% and 10% in sensitivity analysis (Supplementary Fig. S3). All 24 features also exhibited greater BNAC under ROI-relative discretization (all FDR-adjusted *P* values < 0.001; Supplementary Fig. S4).

### Feature reproducibility

#### Inter-reader reproducibility under two discretization strategies

Using identical intersection regions for feature extraction while retaining reader-specific discretization, we isolated reference-dependent variability across four reader-defined ROIs. As expected, CRD yielded identical feature values across readers for all 336 feature–channel combinations (ICC = 1.00; Fig. 4b), whereas RRD exhibited heterogeneous inter-reader reproducibility (Fig. 4a). On original images, 16 of 24 features had ICCs below 0.75, with particularly low values for low gray level emphasis (LGLE), such as GLSZM_LGLZE (0.15), GLSZM_SALGLE (0.13), and GLDM _SDLGLE(0.11). Conversely, features with high gray level emphasis (HGLE), such as GLSZM_LAHGLE, GLDM_LDHGLE, retained ICCs above 0.85 across all channels. Between-strategy differences (ΔICC) were generally evident across the 24 features and 14 image channels, with the most pronounced differences observed in the wavelet-LLL channel (ΔICC range, 0.06–0.95; all FDR-adjusted *P* < 0.05; Fig. 4c).

**Fig. 4.**
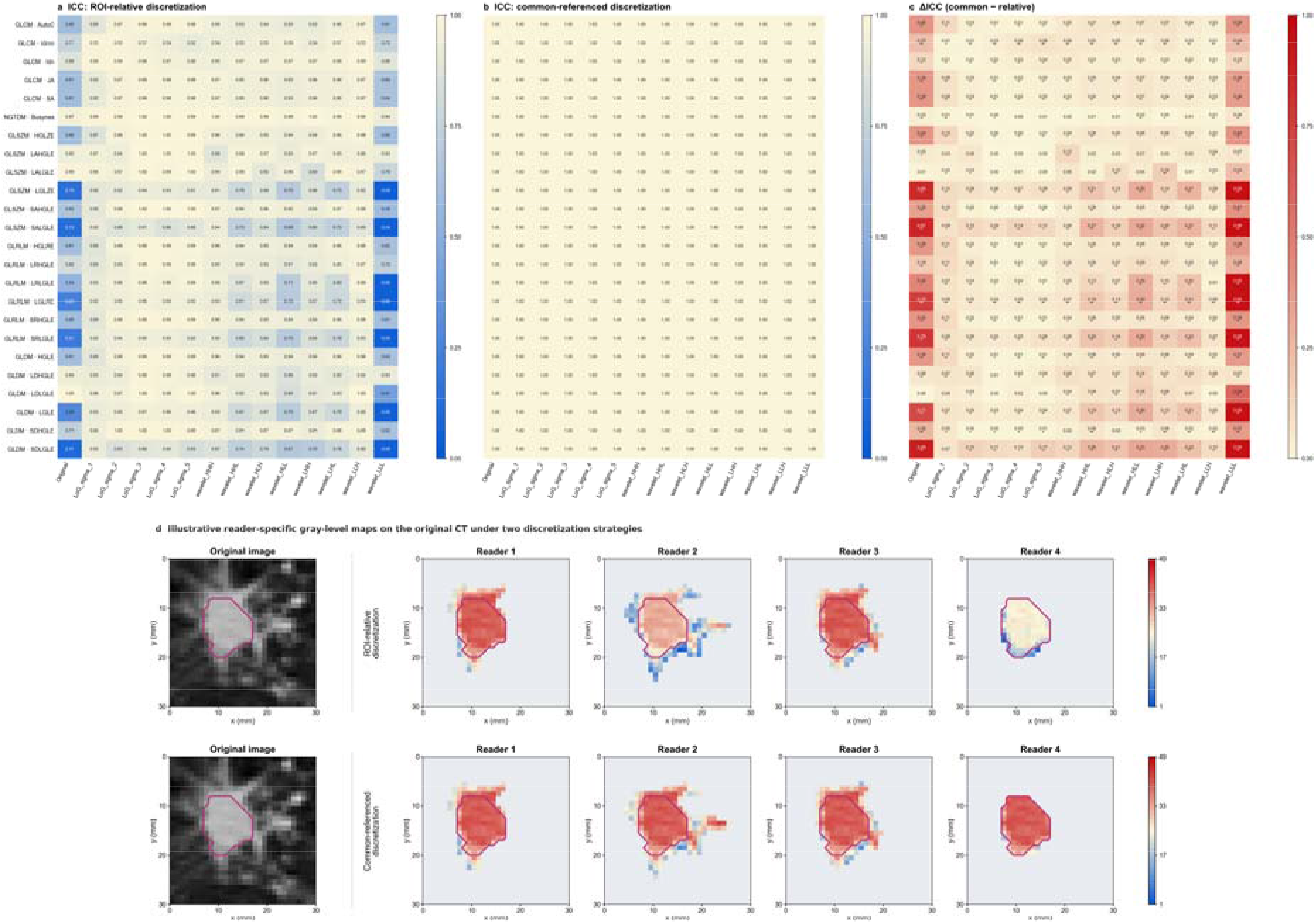
Effects of discretization reference on inter-reader reproducibility. **a,b,** ICCs for 24 gray-level-index-sensitive radiomic features across 14 image channels under ROI-relative (a) and common-reference (b) discretization. **c,** Between-strategy differences in ICC (ΔICC), calculated as common-reference minus ROI-relative discretization. For each lesion, discretization was performed using the four reader-specific segmentations, whereas feature extraction was restricted to their intersection to eliminate differences in voxel composition and spatial boundaries. **d,** Representative CT images illustrating reader-specific gray-level index maps under the two discretization strategies. Colors indicate discretized gray-level indices. ICC, intraclass correlation coefficient; ROI, region of interest; CT, computed tomography; GLCM, gray-level co-occurrence matrix; GLDM, gray-level dependence matrix; GLRLM, gray-level run-length matrix; GLSZM, gray-level size-zone matrix; NGTDM, neighboring gray-tone difference matrix.

Extended BA plots revealed nonzero between-reader variability across all 24 features and 14 image channels under ROI-relative discretization, with substantial dispersion away from SD = 0 for some lesions (Supplementary Figs S5–S18), even among features with high ICCs. Additionally, the extended BA plots further revealed magnitude-dependent reader variability under RRD. Several HGLE features exhibited fan-shaped distributions, with increasing between-reader SD at higher feature values. Conversely, GLCM IDN and IDMN showed decreasing variability as feature values approached 1.00.

An illustrative case on original image demonstrated reader-dependent gray-level mappings under RRD despite an identical feature-extraction region, whereas CRD preserved the mapping within that region (Fig 4d). Additional filtered-image examples revealed more pronounced reader-dependent gray-level index differences in wavelet-LLL than in high-frequency wavelet subbands, and at smaller LoG scales (σ = 1–2 mm) than at larger scales (Supplementary Figs. S19 and S20).

### Test-retest repeatability under two discretization strategies

Pooled across six reconstruction settings, CRD yielded higher CCCs in 79.5% (1602/2016) of feature–channel–setting combinations among the 24 features, with a mean ΔCCC of 0.113 (95% CI: 0.081, 0.144; FDR-adjusted *P* < 0.001). This advantage persisted, although attenuated, across all 75 texture features (61.6% [3878/6300]; mean ΔCCC, 0.047; 95% CI: 0.037, 0.057; FDR-adjusted *P* < 0.001). Among the 24 prespecified features, mean ΔCCC was positive across all six reconstruction settings, with statistically significant improvements in all but one after FDR adjustment—the exception being 2.5-mm STANDARD. The largest improvement occurred at 5-mm slice thickness with the STANDARD kernel (mean ΔCCC, 0.212; 95% CI, 0.155–0.257; Table 2). Feature-level CCC results are provided in Appendix E2.

**Table 2.**
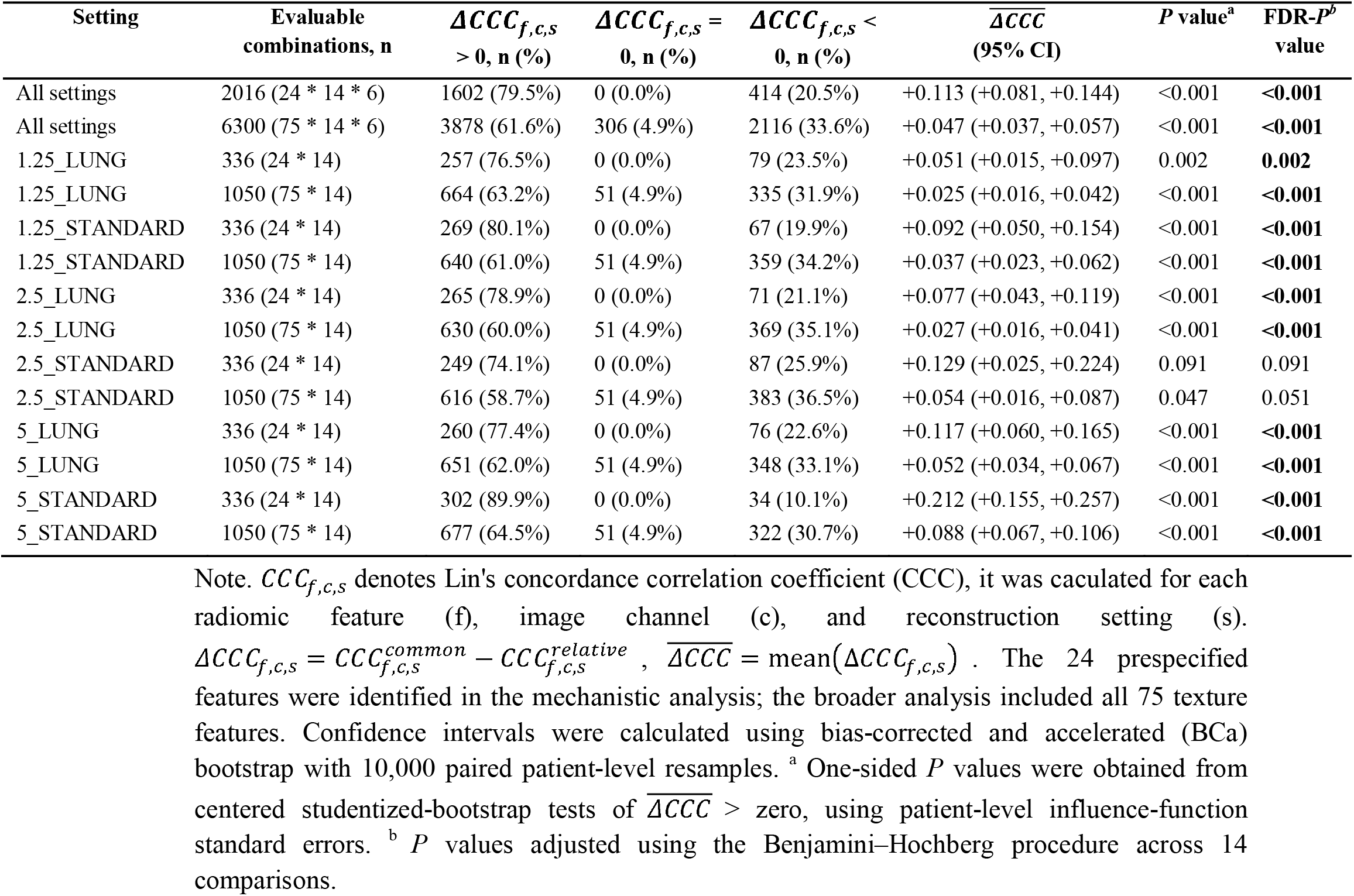
Comparison of test–retest repeatability between discretization strategies across CT reconstruction settings.

### Intensity Representation and Downstream Radiomic Modeling

#### Demographic charateristics of five instutional cohort

The ZJCH training and internal test sets showed comparable demographic and imaging characteristics, with identical malignancy proportions (74.4%). In contrast, the four external cohorts exhibited substantial heterogeneity in patient characteristics, nodule morphology and malignancy distribution (Table 3).

**Table 3.**
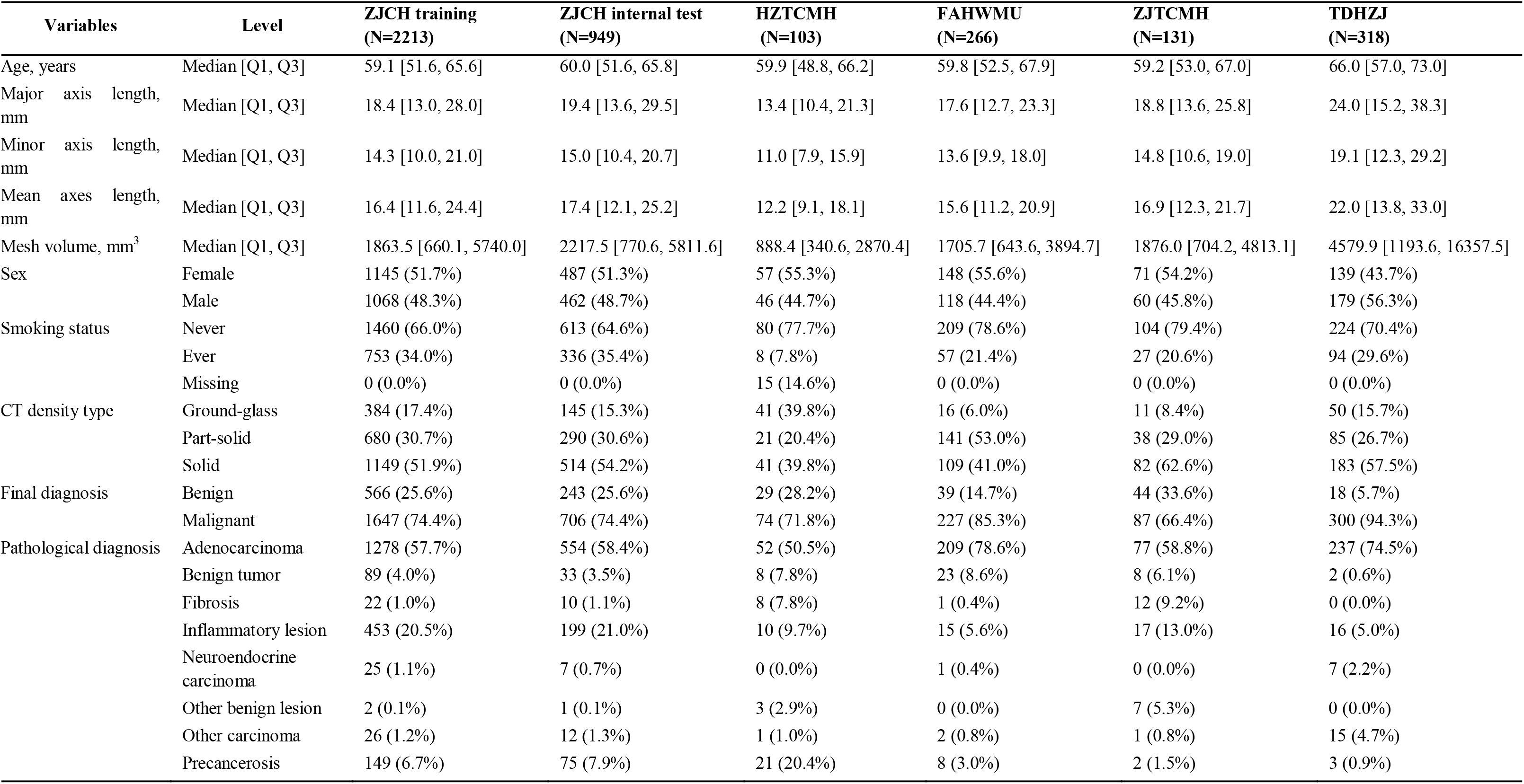
Clinical and CT characteristics of the training, internal test and four external validation cohorts.

| **Variables** | **Level** | **ZJCH training<br>(N=2213)** | **ZJCH internal test<br>(N=949)** | **HZTCMH<br>(N=103)** | **FAHWMU<br>(N=266)** | **ZJTCMH<br>(N=131)** | **TDHZJ<br>(N=318)** |
|---|---|---|---|---|---|---|---|
| Age, years | Median [Q1, Q3] | 59.1 [51.6, 65.6] | 60.0 [51.6, 65.8] | 59.9 [48.8, 66.2] | 59.8 [52.5, 67.9] | 59.2 [53.0, 67.0] | 66.0 [57.0, 73.0] |
| Major axis length, mm | Median [Q1, Q3] | 18.4 [13.0, 28.0] | 19.4 [13.6, 29.5] | 13.4 [10.4, 21.3] | 17.6 [12.7, 23.3] | 18.8 [13.6, 25.8] | 24.0 [15.2, 38.3] |
| Minor axis length, mm | Median [Q1, Q3] | 14.3 [10.0, 21.0] | 15.0 [10.4, 20.7] | 11.0 [7.9, 15.9] | 13.6 [9.9, 18.0] | 14.8 [10.6, 19.0] | 19.1 [12.3, 29.2] |
| Mean axes length, mm | Median [Q1, Q3] | 16.4 [11.6, 24.4] | 17.4 [12.1, 25.2] | 12.2 [9.1, 18.1] | 15.6 [11.2, 20.9] | 16.9 [12.3, 21.7] | 22.0 [13.8, 33.0] |
| Mesh volume, mm<sup>3</sup> | Median [Q1, Q3] | 1863.5 [660.1, 5740.0] | 2217.5 [770.6, 5811.6] | 888.4 [340.6, 2870.4] | 1705.7 [643.6, 3894.7] | 1876.0 [704.2, 4813.1] | 4579.9 [1193.6, 16357.5] |
| Sex | Female | 1145 (51.7%) | 487 (51.3%) | 57 (55.3%) | 148 (55.6%) | 71 (54.2%) | 139 (43.7%) |
|  | Male | 1068 (48.3%) | 462 (48.7%) | 46 (44.7%) | 118 (44.4%) | 60 (45.8%) | 179 (56.3%) |
| Smoking status | Never | 1460 (66.0%) | 613 (64.6%) | 80 (77.7%) | 209 (78.6%) | 104 (79.4%) | 224 (70.4%) |
|  | Ever | 753 (34.0%) | 336 (35.4%) | 8 (7.8%) | 57 (21.4%) | 27 (20.6%) | 94 (29.6%) |
|  | Missing | 0 (0.0%) | 0 (0.0%) | 15 (14.6%) | 0 (0.0%) | 0 (0.0%) | 0 (0.0%) |
| CT density type | Ground-glass | 384 (17.4%) | 145 (15.3%) | 41 (39.8%) | 16 (6.0%) | 11 (8.4%) | 50 (15.7%) |
|  | Part-solid | 680 (30.7%) | 290 (30.6%) | 21 (20.4%) | 141 (53.0%) | 38 (29.0%) | 85 (26.7%) |
|  | Solid | 1149 (51.9%) | 514 (54.2%) | 41 (39.8%) | 109 (41.0%) | 82 (62.6%) | 183 (57.5%) |
| Final diagnosis | Benign | 566 (25.6%) | 243 (25.6%) | 29 (28.2%) | 39 (14.7%) | 44 (33.6%) | 18 (5.7%) |
|  | Malignant | 1647 (74.4%) | 706 (74.4%) | 74 (71.8%) | 227 (85.3%) | 87 (66.4%) | 300 (94.3%) |
| Pathological diagnosis | Adenocarcinoma | 1278 (57.7%) | 554 (58.4%) | 52 (50.5%) | 209 (78.6%) | 77 (58.8%) | 237 (74.5%) |
|  | Benign tumor | 89 (4.0%) | 33 (3.5%) | 8 (7.8%) | 23 (8.6%) | 8 (6.1%) | 2 (0.6%) |
|  | Fibrosis | 22 (1.0%) | 10 (1.1%) | 8 (7.8%) | 1 (0.4%) | 12 (9.2%) | 0 (0.0%) |
|  | Inflammatory lesion | 453 (20.5%) | 199 (21.0%) | 10 (9.7%) | 15 (5.6%) | 17 (13.0%) | 16 (5.0%) |
|  | Neuroendocrine carcinoma | 25 (1.1%) | 7 (0.7%) | 0 (0.0%) | 1 (0.4%) | 0 (0.0%) | 7 (2.2%) |
|  | Other benign lesion | 2 (0.1%) | 1 (0.1%) | 3 (2.9%) | 0 (0.0%) | 7 (5.3%) | 0 (0.0%) |
|  | Other carcinoma | 26 (1.2%) | 12 (1.3%) | 1 (1.0%) | 2 (0.8%) | 1 (0.8%) | 15 (4.7%) |
|  | Precancerosis | 149 (6.7%) | 75 (7.9%) | 21 (20.4%) | 8 (3.0%) | 2 (1.5%) | 3 (0.9%) |

Compared with the training cohort, TDHZJ had an older population (median age, 66.0 versus 59.1 years), larger nodules (median volume, 4,579.9 versus 1,863.5 mm³), and a higher malignancy proportion (94.3% versus 74.4%). Conversely, ZJTCMH more closely resembled the training cohort in age (59.2 versus 59.1 years), male proportion (45.8% versus 48.3%), median nodule volume (1,876.0 versus 1,863.5 mm³) and adenocarcinoma proportion (58.8% versus 57.7%). Nodule density distributions also varied, with ground-glass nodules accounting for 39.8% of cases in HZTCMH versus 17.4% in ZJCH training, and part-solid nodules accounting for 53.0% in FAHWMU versus 30.7% in ZJCH training. Across the external cohorts, malignancy proportions ranged from 66.4% to 94.3%.

### Intensity-related semantic comparability across lesions

Across lesions, CRD generally strengthened the associations between LGLE features and the P10 of CT attenuation, as well as between HGLE features and the P90, compared with RRD (Fig. 5). Conversely, RRD showed significantly stronger associations with attenuation range for many features, suggesting greater dependence on relative within-lesion attenuation variation rather than absolute attenuation levels. These findings suggest that CRD better preserves consistent attenuation-related feature interpretation across lesions. Additionally, CRD reduced the associations with lesion volume for 22 of the 24 gray-level-sensitive features. For example, the absolute Spearman correlation with volume decreased significantly (*P* < 0.01) from 0.55 to 0.22 for GLDM_SDLGLE and from 0.44 to 0.10 for GLSZM_LGLE.

**Fig. 5.**
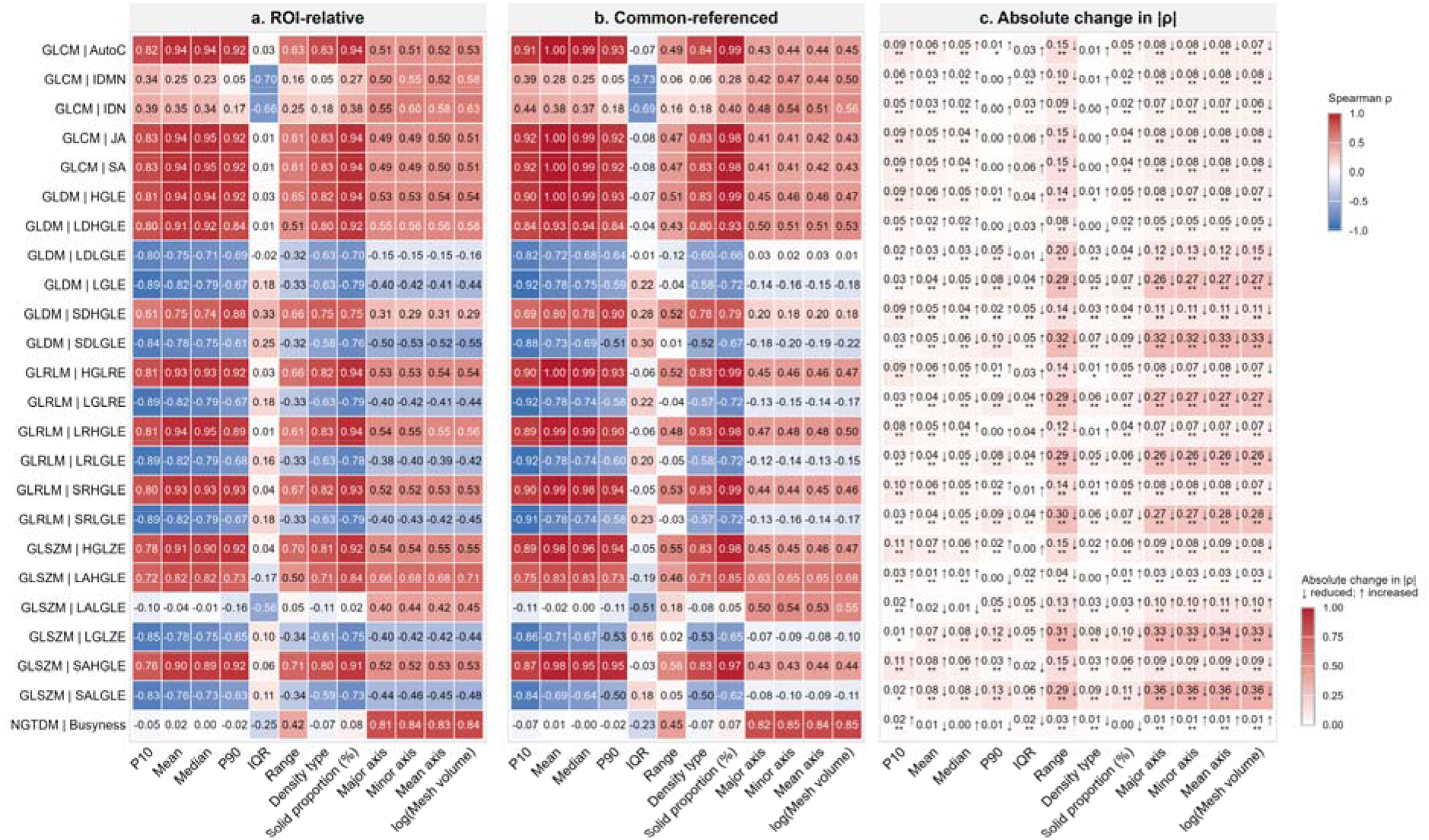
Associations of gray-level-index-sensitive radiomic features with CT attenuation and lesion characteristics. **a,b,** Spearman correlation coefficients (ρ) between 24 gray-level-index-sensitive radiomic features and first-order attenuation descriptors, CT density type, solid proportion, lesion dimensions and volume in the ZJCH training cohort, using ROI-relative (a) and common-reference (b) discretization. **c,** Between-strategy differences in absolute correlation strength (|ρ|). Cell values indicate the magnitude of change, with upward and downward arrows denoting increased and decreased |ρ|, respectively, under common-reference discretization relative to ROI-relative discretization. ZJCH, Zhejiang Cancer Hospital; ROI, region of interest; GLCM, gray-level co-occurrence matrix; GLDM, gray-level dependence matrix; GLRLM, gray-level run-length matrix; GLSZM, gray-level size-zone matrix; NGTDM, neighbouring gray-tone difference matrix; P10, 10th percentile; P90, 90th percentile; IQR, interquartile range.

### Feature selection comparison and model development

Following RVC-based robustness filtering in the ZJCH training cohort, 374 features were retained under CRD and 313 under RRD. Subsequent mRMR selection and fivefold cross-validation–based optimization of feature number and XGBoost hyperparameters yielded final models containing 16 features each (Appendix E3). Only three features were shared between the two models, corresponding to a Jaccard index of 0.103 (Fig. 6a), indicating marked differences in the feature sets selected under the two discretization strategies.

**Fig. 6.**
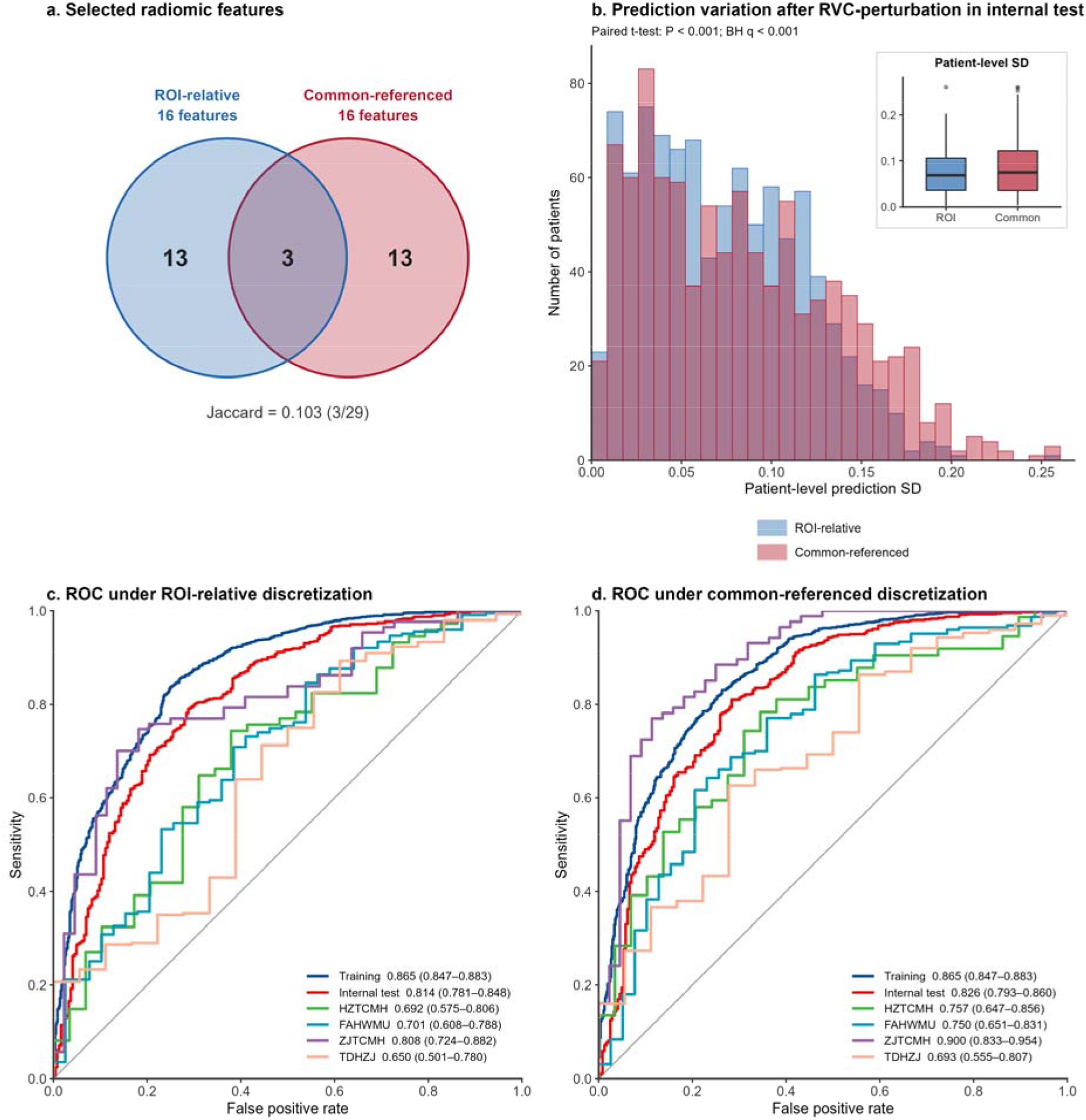
Impact of discretization strategy on radiomic feature selection, prediction stability and multicentre discrimination. **a,** Overlap of radiomic features selected under ROI-relative and common-reference discretization. **b,** Distribution of patient-level prediction variability in the internal test cohort under 30 RVC perturbations. Prediction variability was quantified as the within-patient standard deviation (SD) of predicted probabilities, with inset boxplots summarizing the distributions. **c,d,** Receiver operating characteristic (ROC) curves for models developed using ROI-relative (c) and common-reference (d) discretization, evaluated in the training, internal test and four independent external validation cohorts.

### Predictive stability and external generalizability

Both discretization strategies achieved identical discrimination in the training set (AUC, 0.865; 95% CI, 0.847–0.883), with comparable performance in the internal test set (RRD: 0.814 [0.781–0.848]; CRD: 0.826 [0.793–0.860]; Fig. 6c,d). Despite this similarity, RRD yielded lower patient-level prediction variability under RVC perturbations in the internal test set, with a mean prediction SD of 0.073 (95% CI, 0.070–0.076), compared with 0.083 (95% CI, 0.079–0.086) for CRD (FDR-adjusted *P* < 0.001; Fig. 6b).

In contrast, CRD consistently achieved higher AUCs across all four external validation cohorts, with absolute improvements ranging from 0.043 to 0.092 (Fig. 6c,d). The largest improvement was observed in ZJTCMH (0.900 versus 0.808; FDR-adjusted *P* < 0.001), while the difference in FAHWMU approached statistical significance after FDR correction (0.750 versus 0.701; FDR-adjusted *P* = 0.060). CRD also achieved significantly lower Brier scores in FAHWMU (0.131 versus 0.153), ZJTCMH (0.123 versus 0.169) and TDHZJ (0.115 versus 0.131; all FDR-adjusted *P* < 0.01), whereas no significant difference was observed in HZTCMH (0.185 versus 0.184; FDR-adjusted *P* = 0.906). Additional log-loss and calibration results are provided in Appendix E3.

SHAP analysis revealed distinct patterns of feature importance between the two models. The original-image median intensity was the most influential predictor in the RRD model, whereas short-run HGLE, one of the 24 gray-level-index-dependent features, ranked highest in the CRD model (Supplementary Fig. S21).

## Discussion

In this multicohort study using lung CT as a calibrated imaging testbed, we identified gray-level referencing as an overlooked methodological determinant of radiomic feature comparability, reproducibility, and downstream predictive performance. Mathematical analyses and controlled experiments demonstrated that RRD can obscure feature responses to absolute intensity shifts and introduce reference-dependent instability, whereas CRD maintains a consistent intensity-to-index mapping across lesions. In clinical data, CRD showed stronger associations with absolute attenuation descriptors, improved test-retest repeatability in most comparisons, and substantially altered feature selection. Notably, greater prediction stability under controlled perturbations did not translate into better external performance, highlighting the distinction between within-lesion robustness, between-lesion semantic comparability, and model generalizability. Together, these findings highlight between-ROI semantic comparability as a distinct consideration, beyond measurement stability, in developing reliable and transferable quantitative imaging biomarkers.

Our literature review revealed substantial reporting gaps in gray-level discretization and image preprocessing practices in multicenter lung CT radiomics studies. None of the 262 studies explicitly reported a common lower discretization reference, and only four reported intensity re-segmentation. This is concerning because the IBSI recommends using the lower bound of a prespecified re-segmentation range as a common reference for FBS discretization fot calibrated images^8^. However, applying the same re-segmentation range does not necessarily establish a common discretization reference in PyRadiomics, where gray-level indices are assigned relative to each ROI’s lowest occupied bin. Consider illustrative attenuation ranges of −800 to −400 HU for a pure ground-glass nodule, −850 to 150 HU for a part-solid nodule, and −500 to 200 HU for a solid nodule. Even with an identical re-segmentation range of −1000 to 400 HU, their indexing origins differ. Consequently, the same attenuation value can map to different gray-level indices across lesions. This explains why RRD can leave index-sensitive features unchanged after uniform 25-HU shifts, despite changes in absolute attenuation. Consistently, our analysis also showed weaker associations between gray-level-emphasis features and first-order attenuation descriptors under RRD, indicating reduced preservation of attenuation-related information across lesions. This may compromise the semantic comparability of radiomic features across ROIs, even when individual features remain stable within each ROI. This concern also extends to filtered images, where consistent indexing requires channel-specific references rather than the original intensity-based re-segmentation bounds.

More broadly, this mechanism is not specific to lung CT: analogous ROI-relative indexing in other quantitatively calibrated images can disrupt intensity-to-index correspondence across ROIs, potentially compromising the comparability of index-sensitive radiomic features.

Our controlled experiments and mathematical analyses identified 24 features sensitive to gray-level index translation. Their definitions revealed dependencies on absolute gray-level indices, their squared or inverse-squared values, or related index-dependent terms. Several of these features have been incorporated into published radiomic prediction models, in some cases as dominant predictors^23–30^, suggesting that gray-level referencing may have implications beyond feature interpretation and extend to exsisting predictive performance. Importantly, RRD introduces a second, distinct vulnerability: when segmentation variability, image noise or reconstruction differences alter the lowest occupied bin, the indexing origin shifts, potentially changing the indices of otherwise unchanged voxels. In contrast, CRD maintains a fixed indexing origin, preventing this global reindexing. Our reproducibility analyses supported this mechanism. In the LIDC-IDRI inter-reader experiment, radiomic features were extracted from identical intersection regions while preserving reader-specific discretization, isolating the effects of segmentation-dependent indexing. Across six reconstruction settings in RIDER Lung CT, common-reference discretization yielded higher CCCs in 1,602 of 2,016 feature–channel–setting comparisons (79.5%). Interestingly, most of the 24 features also exhibited weaker associations with lesion volume under CRD, addressing another recognized methodological concern in radiomics: volume dependence^31–34^. One possible explanation is that larger lesions are more likely to encompass extreme low-intensity values, thereby introducing an indirect dependence on volume when the indexing origin is determined by the lesion-specific minimum. By decoupling the indexing origin from local intensity extrema, CRD may mitigate this additional source of volume dependence. Nevertheless, consistent indexing cannot eliminate instability arising from changes in voxel values, spatial texture or reconstruction characteristics, and several features remained insufficiently repeatable. These findings indicate that CRD addresses a specific, previously underappreciated source of radiomic variability rather than resolving all sources of measurement instability.

These discretization-dependent differences extended to downstream radiomic modeling. Despite identical modeling procedures, the two strategies selected markedly different feature sets, with only three of 29 unique features shared between the final models (Jaccard index = 0.103). This divergence may reflect differences not only in feature robustness and redundancy but also in the preservation of attenuation-related information that may capture biologically meaningful differences between lesions. Interestingly, RRD yielded lower prediction variability under RVC perturbations in the internal test cohort, despite both strategies undergoing the same stringent ICC-based feature filtering. Although previous studies have demonstrated the benefits of robustness-based feature selection for model stability^35,36^, our findings suggest that greater perturbation-based stability does not necessarily translate into superior external generalizability. As discussed above, improved within-ROI stability does not necessarily ensure semantic comparability across ROIs, a limitation that may be amplified by cross-centre heterogeneity. Consistent with this possibility, CRD achieved higher AUCs across all four external cohorts and significantly lower Brier scores in three, suggesting that perturbation robustness alone may be insufficient to ensure model generalizability^37^. Differences in attenuation-related feature representation may contribute to the observed external performance differences, although this mechanism cannot be established from the present comparisons. Notably, substantial heterogeneity remained even under CRD, with AUCs ranging from 0.900 in ZJTCMH to 0.693 in TDHZJ. The former more closely resembled the training cohort in several patient and lesion characteristics, whereas the latter exhibited greater case-mix differences. Although not establishing causality, these findings suggest that consistent discretization is only one prerequisite for reliable model transportability, underscoring the continued importance of representative development data and external validation across heterogeneous populations.

In addition, an unexpected finding emerged from the consensus-region inter-reader analysis: HGLE features generally exhibited higher ICCs than their LGLE counterparts, while wavelet-HHH features consistently showed higher ICCs than wavelet-LLL features. This contrasts with previous studies reporting greater repeatability for low-frequency wavelet features. For example, Gong et al. reported median ICCs of 0.64 for wavelet-LLL and 0.14 for wavelet-HHH^38^, while Gao et al. observed substantially higher CCC for wavelet-LLL than wavelet-HHH features in pulmonary nodules^39^. These discrepancies may reflect differences in the sources of measurement variability: unlike conventional repeatability studies, our experiment maintained an identical feature-extraction region across readers, isolating the effects of segmentation-dependent gray-level indexing. More importantly, our extended BA analyses revealed substantial magnitude-dependent reader variability, even among features with relatively high ICCs. This apparent discrepancy is consistent with the variance-based nature of ICC, which reflects within-lesion measurement variability relative to between-lesion heterogeneity rather than absolute measurement precision^40^. Features with large between-lesion dispersion may therefore achieve high ICCs despite appreciable reader-dependent variation. Our findings underscore that high inter-reader ICC does not necessarily imply negligible measurement variability, particularly when measurement dispersion increases with feature magnitude. Complementary agreement analyses are therefore essential for distinguishing relative reliability from the magnitude and pattern of measurement variability.

Several limitations define the scope of these conclusions. First, the RIDER cohort contained only 32 patients, limiting precision despite analysis across six reconstruction settings. Second, the consensus-region experiment isolated reference-dependent variation but did not capture the full effects of segmentation disagreement in clinical practice. More broadly, CRD does not eliminate variability arising from image acquisition, reconstruction, resampling, or segmentation. Third, our empirical analyses were limited to lung CT, PyRadiomics, and selected FBS settings. However, the underlying mechanisms arise from ROI-dependent gray-level indexing and the mathematical definitions of index-sensitive features, and may therefore extend to other quantitatively calibrated imaging modalities using analogous indexing. Yet their effects on feature reproducibility and downstream prediction require task-specific validation.

## Conclusion

Using lung CT as a calibrated imaging testbed, we identified gray-level referencing as an overlooked determinant of radiomic feature comparability, reproducibility, and downstream predictive performance. RRD can introduce reference-dependent variability and compromise attenuation-related semantic comparability across lesions, even when features or predictions remain stable under controlled perturbations. CRD improved feature reproducibility in most comparisons and achieved higher AUC point estimates across all four external cohorts, although substantial between-centre heterogeneity persisted. Together, these findings highlight between-lesion semantic comparability as a distinct consideration alongside measurement stability when evaluating the reliability and generalizability of quantitative imaging biomarkers.

## Supporting information

Supplementarty Mehthods

## Acknowledgments

We thank the clinical and radiology teams at the participating institutions for their support with cohort assembly and image review.

## Author Contributions

J.C. conceived and led the study, contributing to study design, methodology, data collection, statistical analysis, interpretation, and manuscript preparation. C.H. and Q.Z. contributed to conceptualization, methodology, data collection and analysis, and manuscript revision. C.H., Y.L., M.L., and J.W. conducted literature screening and data extraction. X.Z. and W.P. contributed to manuscript review and editing. X.Z., K.C., and Y.N. contributed to clinical data collection and interpretation. X.D. and L.S. contributed to supervision, project administration, funding acquisition, and critical manuscript revision. All authors participated in scientific discussions, provided critical feedback, and approved the final manuscript.

## Funding

This work was supported by the National Natural Science Foundation of China (Grant Nos. 82272085 and 82572324) and the Natural Science Foundation of Zhejiang Province, China (Grant No. LHDMD26H160002).

## Competing Interests

The authors declare no competing interests.

## Data Availability Statement

The LIDC-IDRI and RIDER Lung CT datasets are publicly available from The Cancer Imaging Archive (https://doi.org/10.7937/K9/TCIA.2015.LO9QL9SX and https://doi.org/10.7937/K9/TCIA.2015.U1X8A5NR, respectively). Patient-level data from the five institutional cohorts are not publicly available due to patient privacy and ethical restrictions. Access to de-identified data may be considered upon reasonable request to the corresponding authors, subject to approval by the relevant institutions and applicable ethical and data protection requirements.

## Notes

### Competing Interest Statement

The authors have declared no competing interest.

### Author Declarations

The Institutional Review Board of Zhejiang Cancer Hospital gave ethical approval for this work (IRB-2025-549 and IRB-2026-776). Informed consent was obtained from all study participants.

