## Supplementary Figures S1-S21 for "Beyond stability: gray-level referencing shapes radiomic comparability and generalizability"

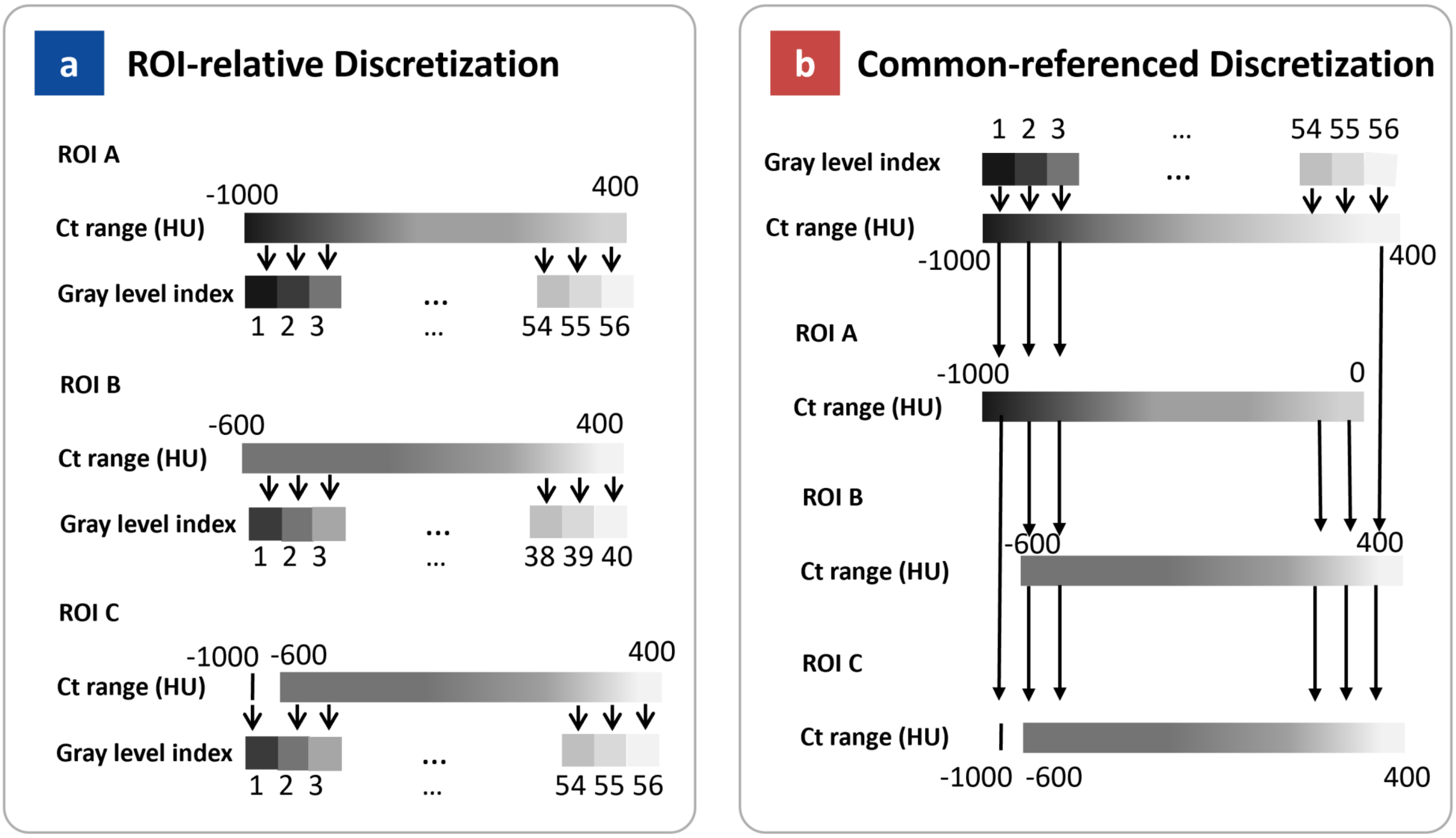



Supplementary Fig. S1 | Schematic illustration of ROI-relative and common-reference discretization. a, ROI-relative discretization assigns gray-level indices starting from the lowest occupied bin within each ROI, resulting in different mappings between CT attenuation values and gray-level indices across lesions. b, Common-reference discretization uses a fixed lower reference and a shared bin width, establishing a consistent HU-to-gray-level mapping across ROIs regardless of their attenuation distributions. HU, Hounsfield unit; ROI, region of interest.

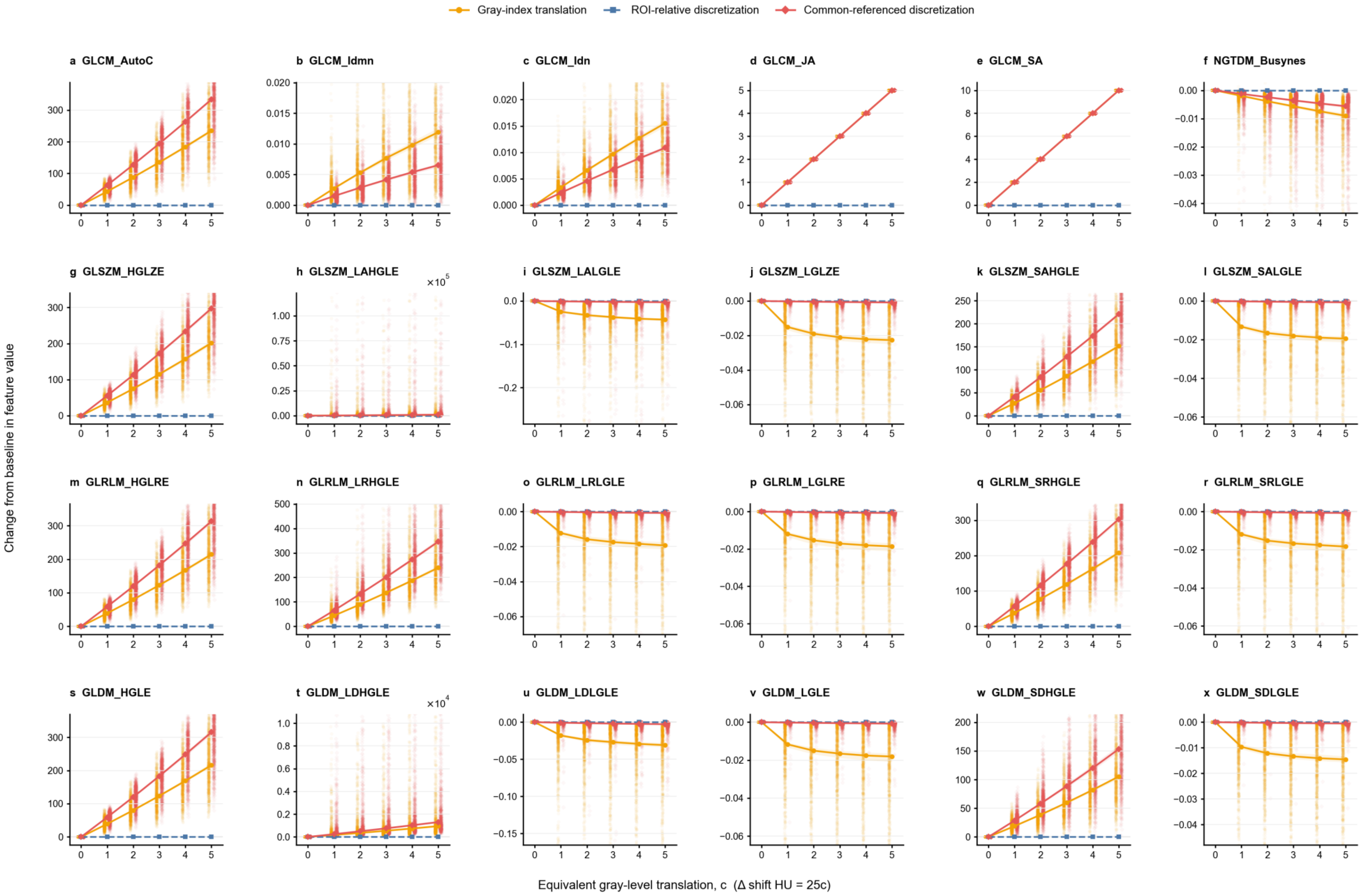



Supplementary Fig. S2 | Responses of the 24 gray-level-responsive features in the mechanistic experiments. Each panel shows the change from baseline in one radiomic feature as a function of equivalent gray-level translation (c; Δ HU = 25c). Orange indicates direct gray-level index translation, blue indicates uniform HU shifts followed by ROI-relative discretization, and red indicates uniform HU shifts followed by common-referenced discretization. Points denote individual lesions and lines denote median responses.

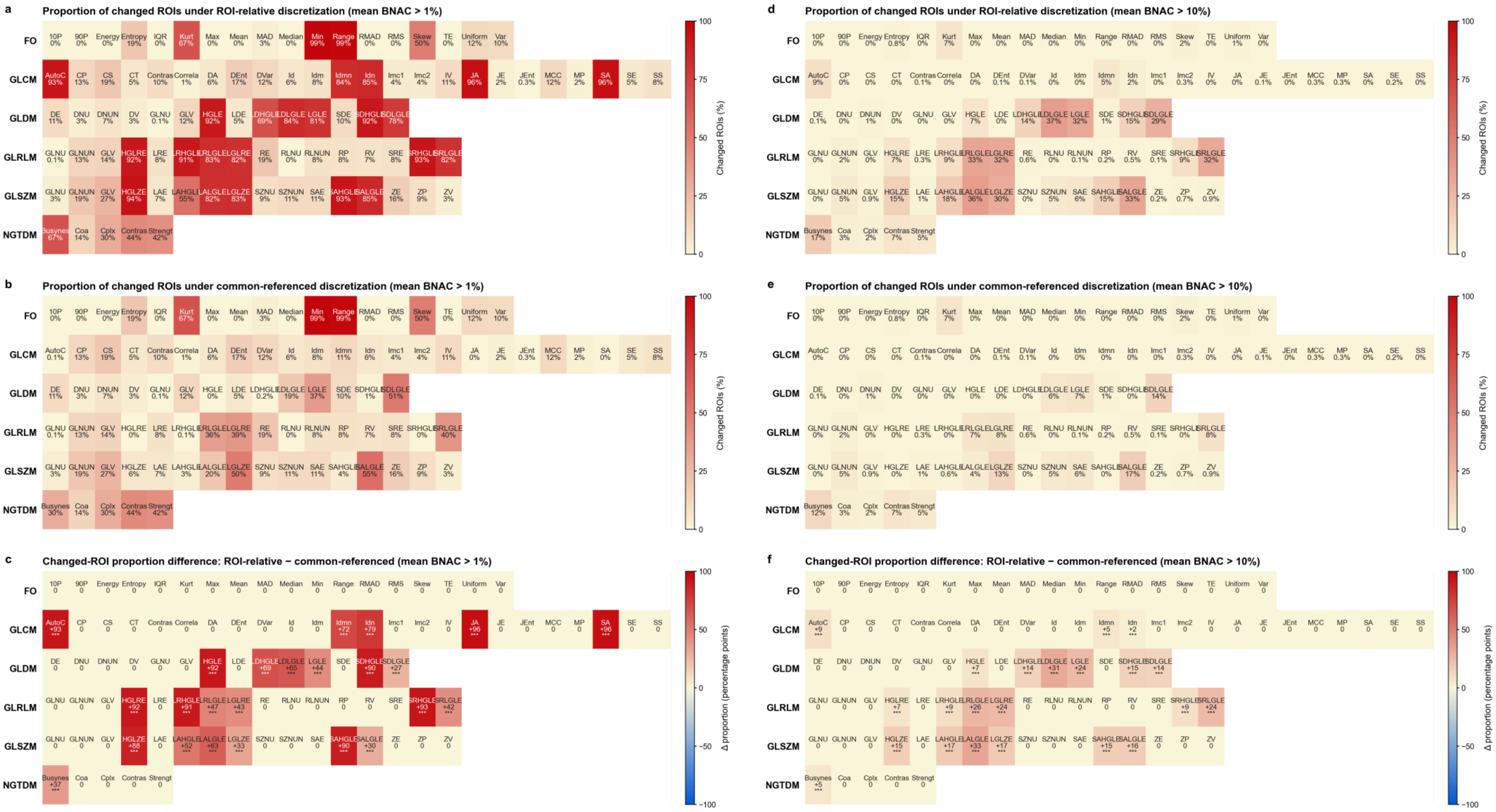


Supplementary Fig. S3 | Sensitivity analysis of lower-tail perturbation effects under different BNAC thresholds. Proportions of changed ROIs under ROI-relative and common-reference discretization, using mean baseline-normalized absolute change (BNAC) thresholds of 1% (a–c) and 10% (d–f). a,d, Proportions of changed ROIs under ROI-relative discretization. b,e, Corresponding proportions under common-reference discretization. c,f, Between-strategy differences in changed-ROI proportions, calculated as ROI-relative minus common-reference discretization (percentage points).

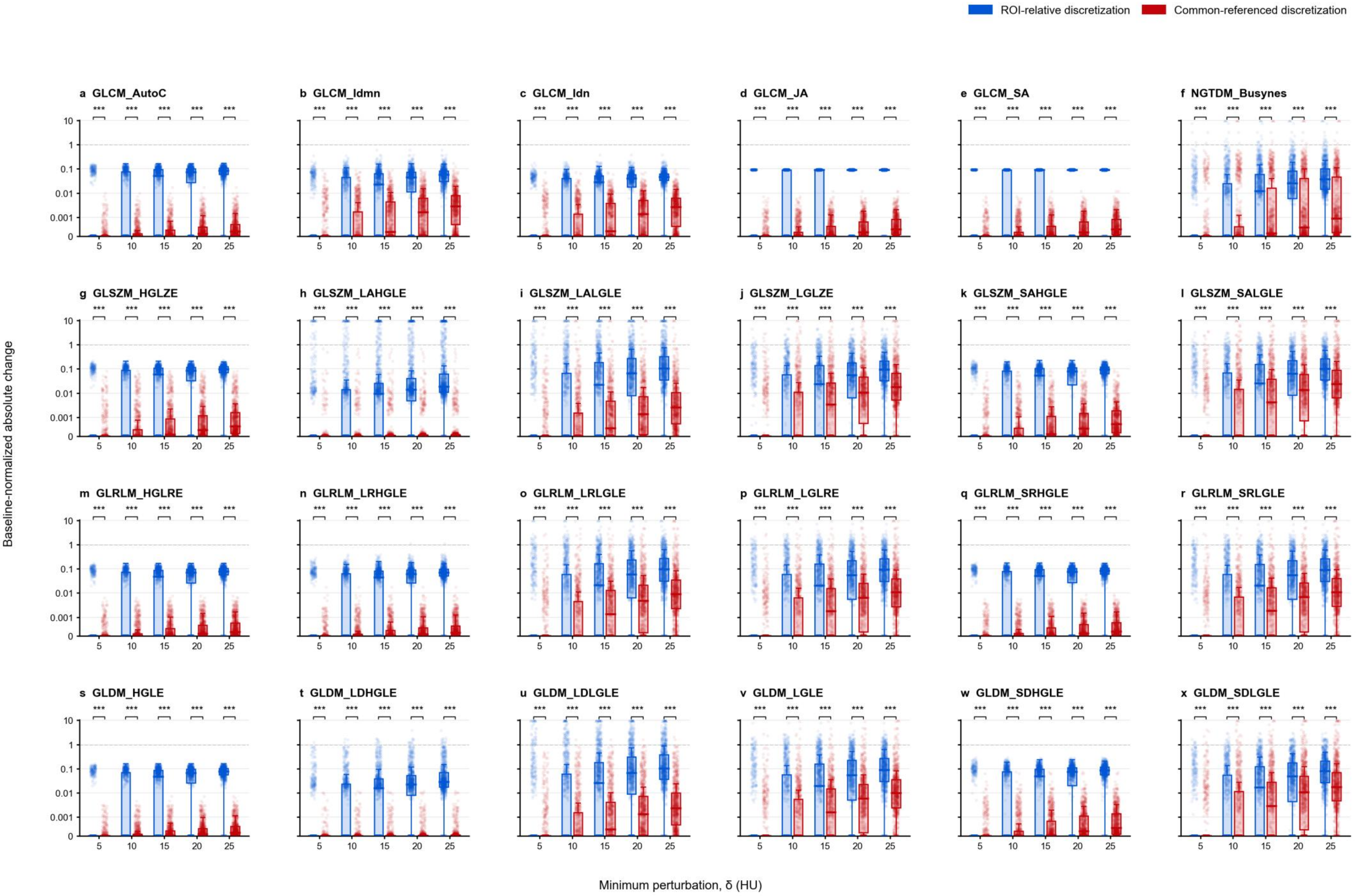


Supplementary Fig. S4 | Feature-specific sensitivity to lower-tail intensity perturbations under two discretization strategies. a–x, Distributions of baseline-normalized absolute change (BNAC) for 24 gray-level-index-sensitive radiomic features under ROI-relative (blue) and common-reference (red) discretization. For each lesion, the minimum voxel attenuation was reduced by 5, 10, 15, 20 or 25 HU, with all other voxel values unchanged. BNAC was calculated by normalizing the absolute feature change to the baseline interquartile range across lesions for each feature and strategy. Points represent individual lesions, and boxplots summarize the distributions at each perturbation level. Between-strategy differences were assessed using two-sided paired Wilcoxon signed-rank tests with Benjamini–Hochberg false discovery rate correction.

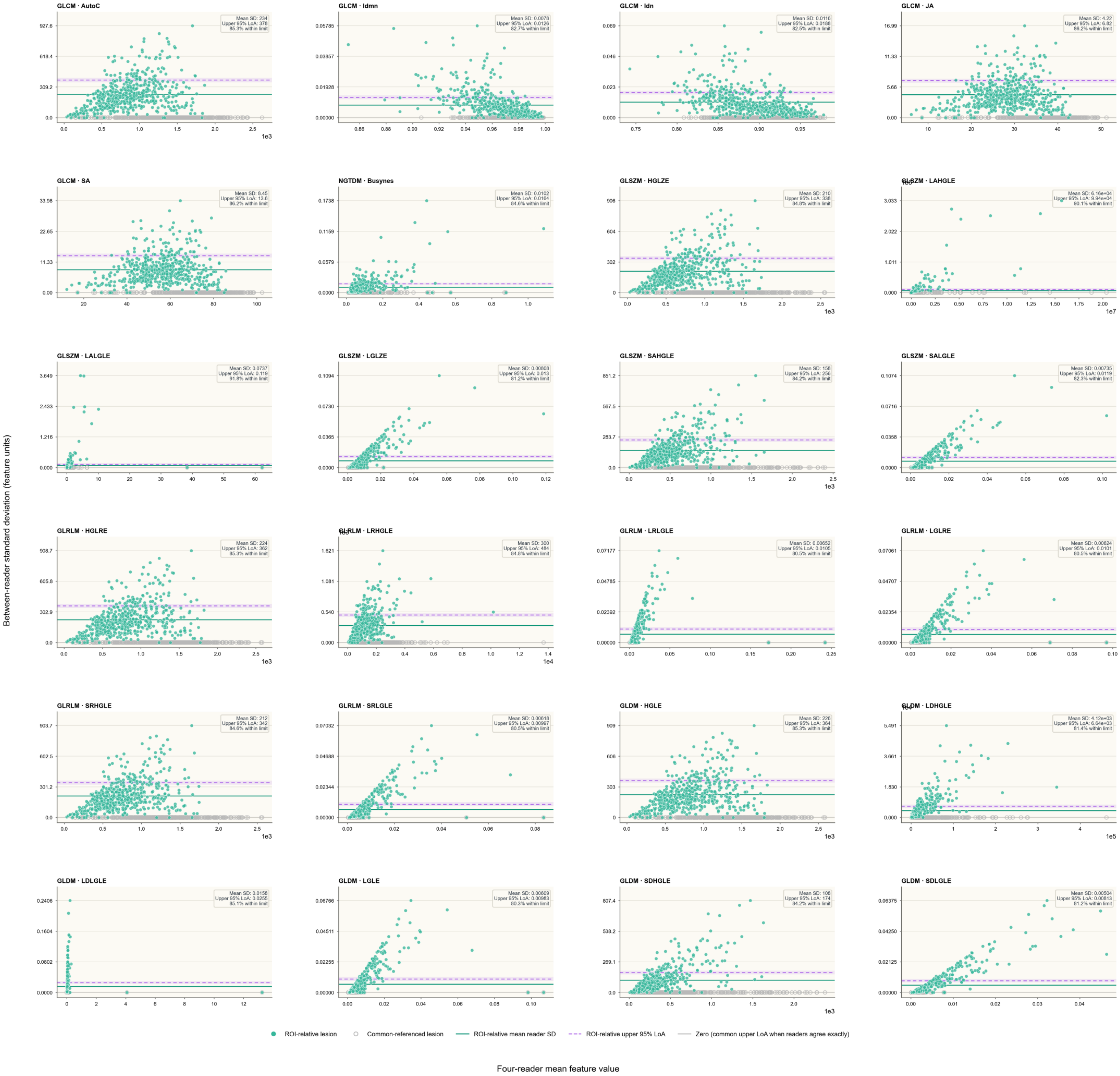


Supplementary Fig. S5 | Inter-reader measurement variability in original CT radiomic features. Extended Bland–Altman plots showing the within-lesion standard deviation across four readers against the corresponding mean for 24 gray-level-index-sensitive radiomic features under ROI-relative (green) and common-reference (gray) discretization.

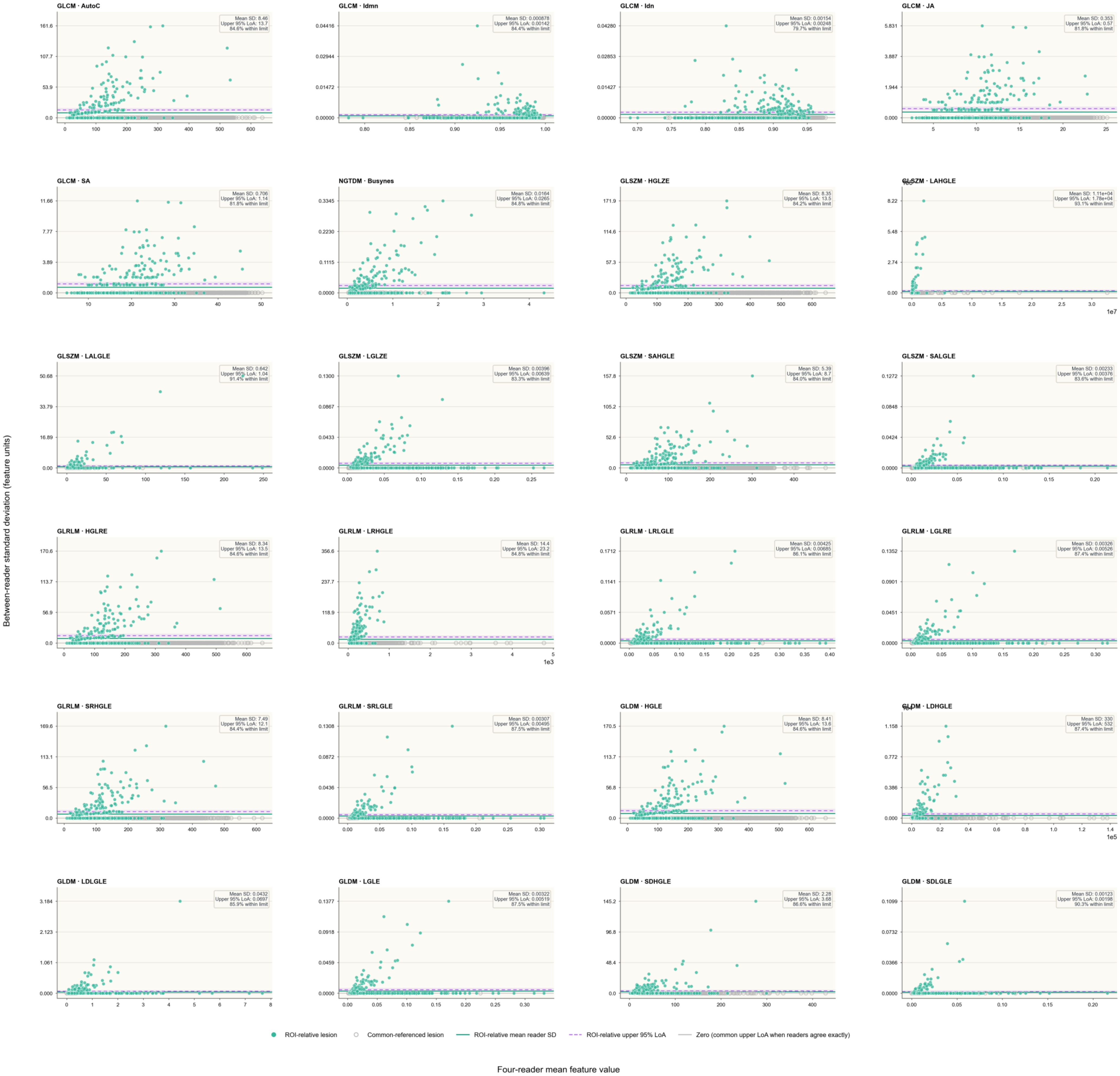



Supplementary Fig. S6 | Inter-reader measurement variability in LoG-filtered ($\sigma = 1$ mm) CT radiomic features. Extended Bland–Altman plots showing the within-lesion standard deviation across four readers against the corresponding mean for 24 gray-level-index-sensitive radiomic features under ROI-relative (green) and common-reference (gray) discretization.

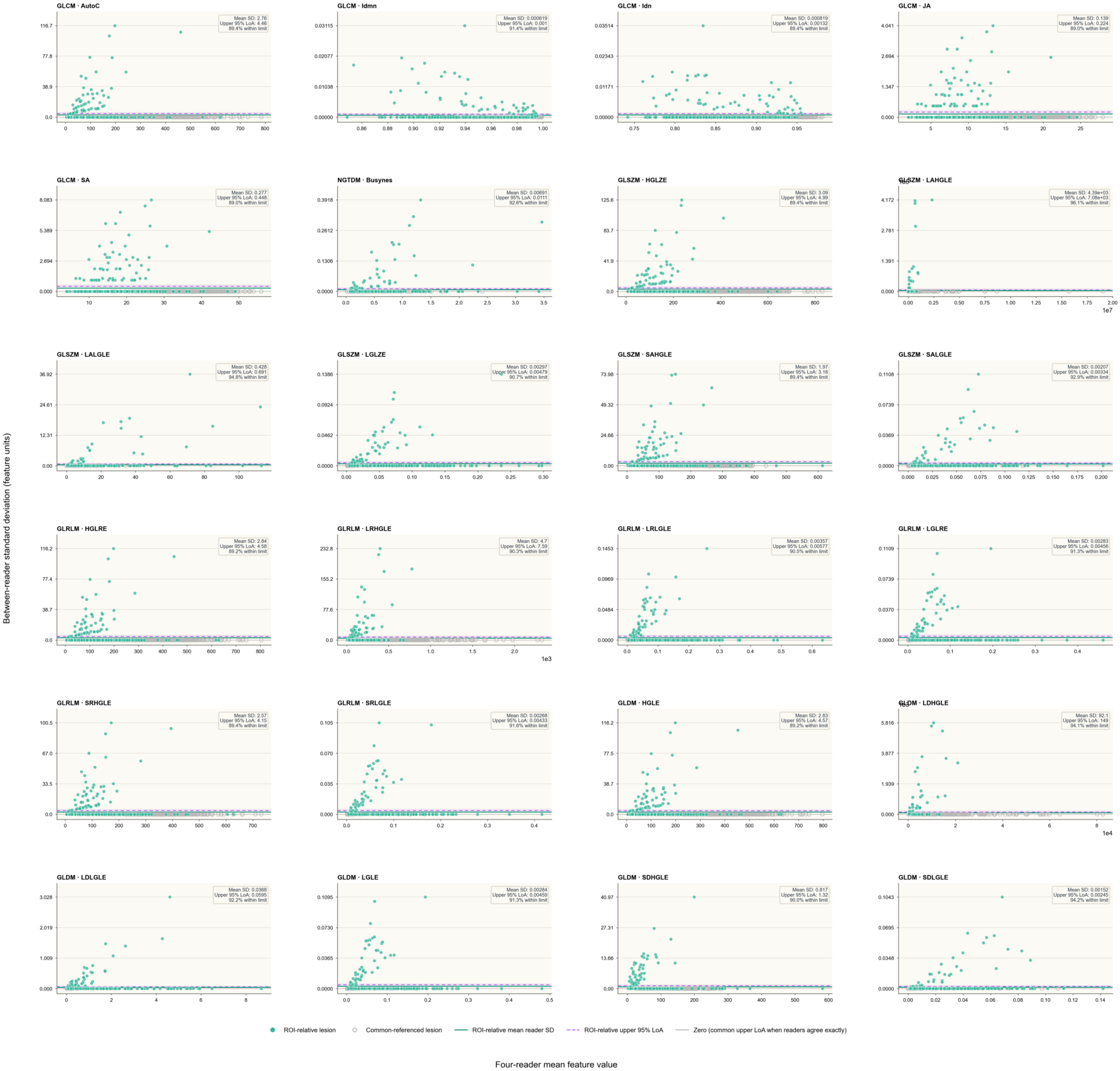


Supplementary Fig. S7 | Inter-reader measurement variability in LoG-filtered ($\sigma = 2$ mm) CT radiomic features. Extended Bland–Altman plots showing the within-lesion standard deviation across four readers against the corresponding mean for 24 gray-level-index-sensitive radiomic features under ROI-relative (green) and common-reference (gray) discretization.

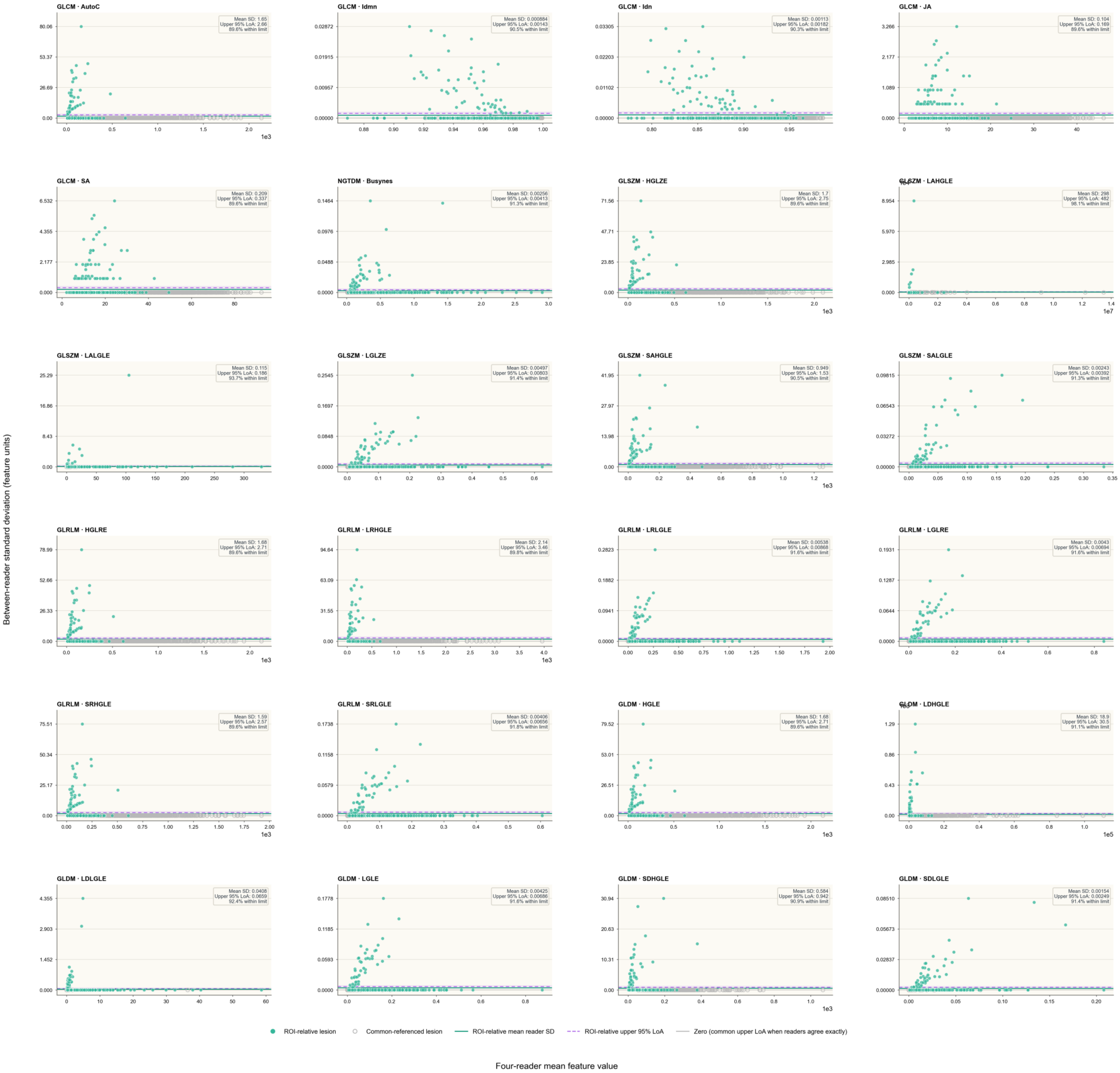


Supplementary Fig. S8 | Inter-reader measurement variability in LoG-filtered ($\sigma = 3$ mm) CT radiomic features. Extended Bland–Altman plots showing the within-lesion standard deviation across four readers against the corresponding mean for 24 gray-level-index-sensitive radiomic features under ROI-relative (green) and common-reference (gray) discretization.

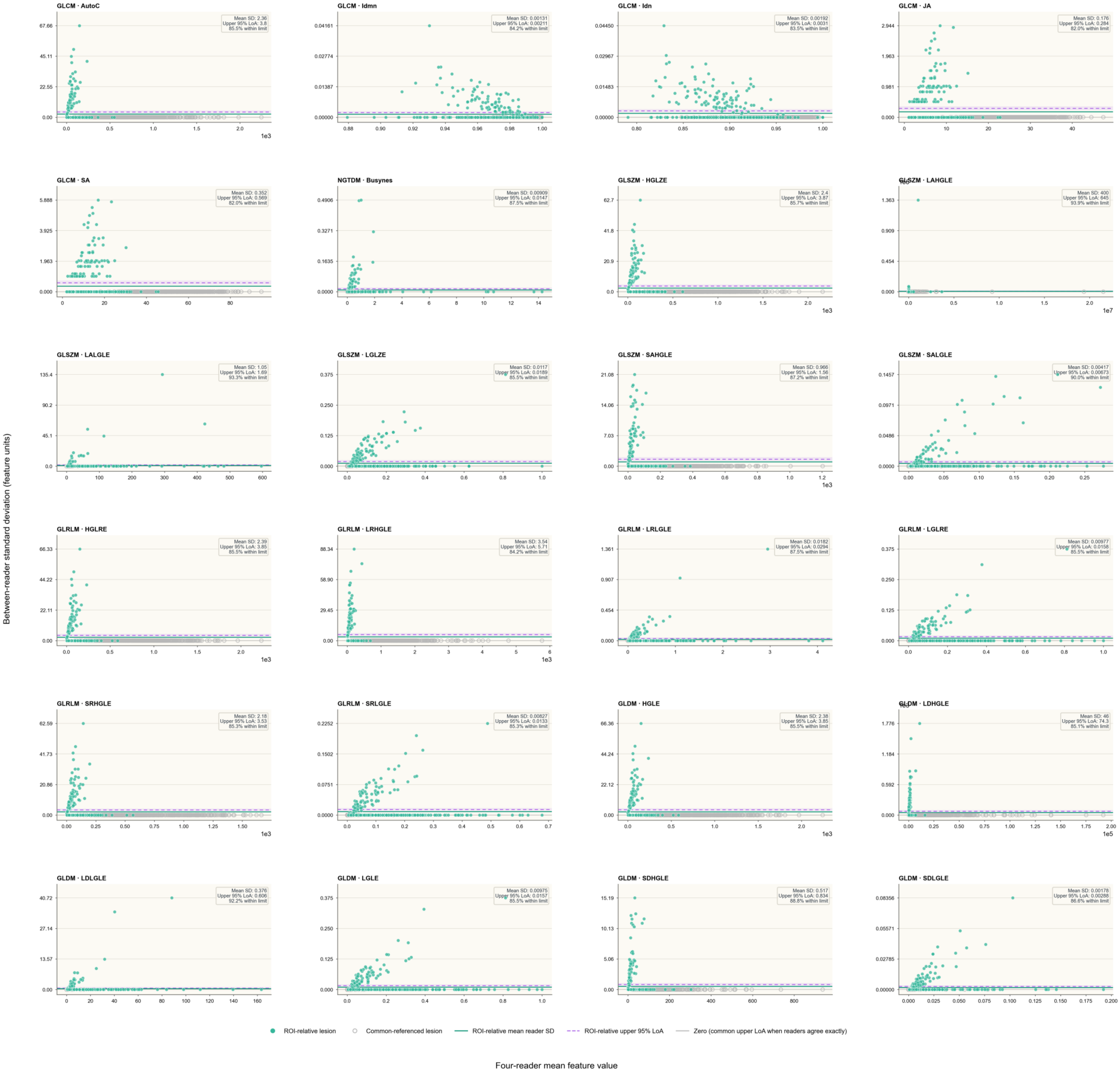


Supplementary Fig. S9 | Inter-reader measurement variability in LoG-filtered ($\sigma = 4$ mm) CT radiomic features. Extended Bland–Altman plots showing the within-lesion standard deviation across four readers against the corresponding mean for 24 gray-level-index-sensitive radiomic features under ROI-relative (green) and common-reference (gray) discretization.

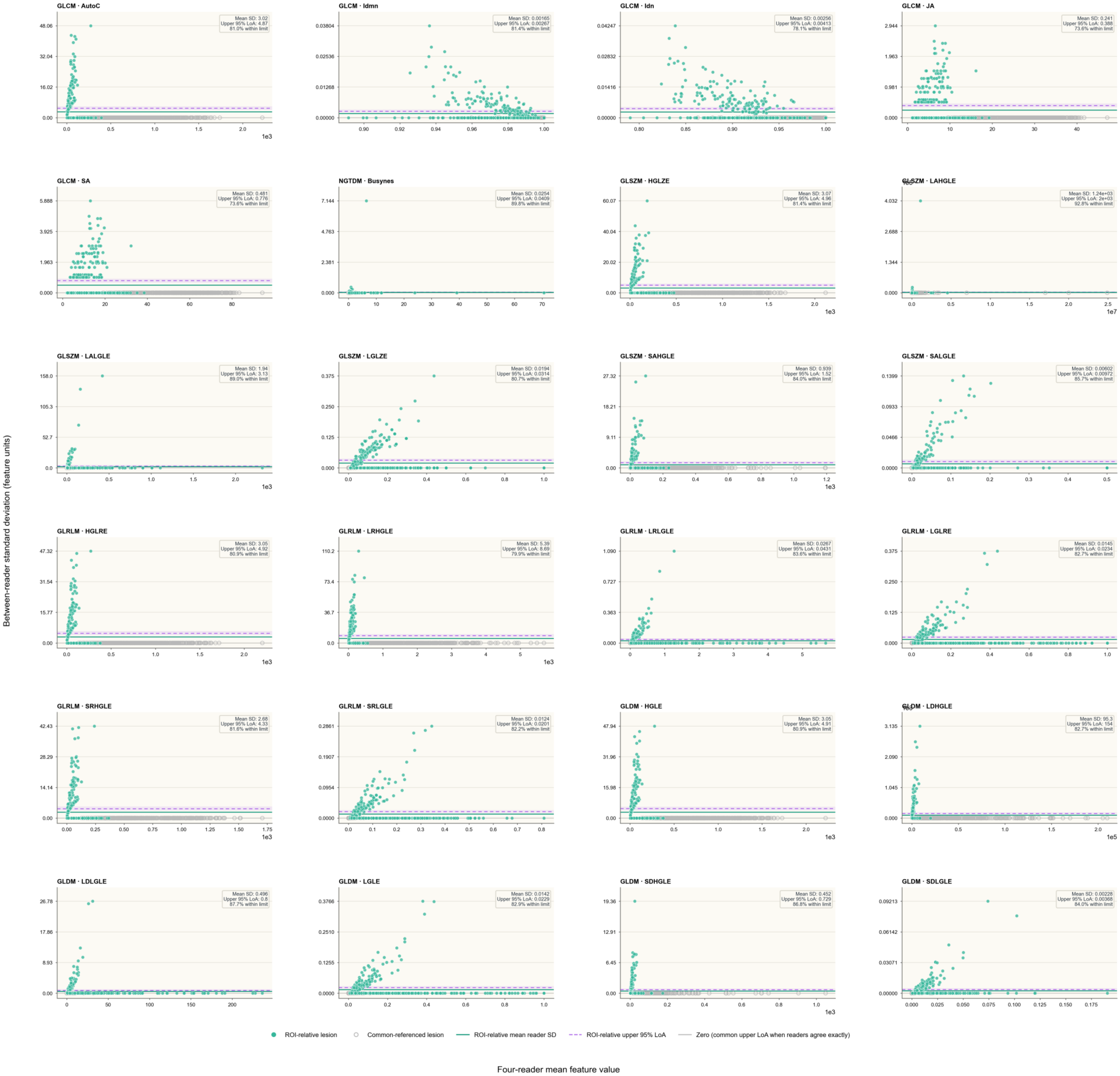


Supplementary Fig. S10 | Inter-reader measurement variability in LoG-filtered ($\sigma = 5$ mm) CT radiomic features. Extended Bland–Altman plots showing the within-lesion standard deviation across four readers against the corresponding mean for 24 gray-level-index-sensitive radiomic features under ROI-relative (green) and common-reference (gray) discretization.

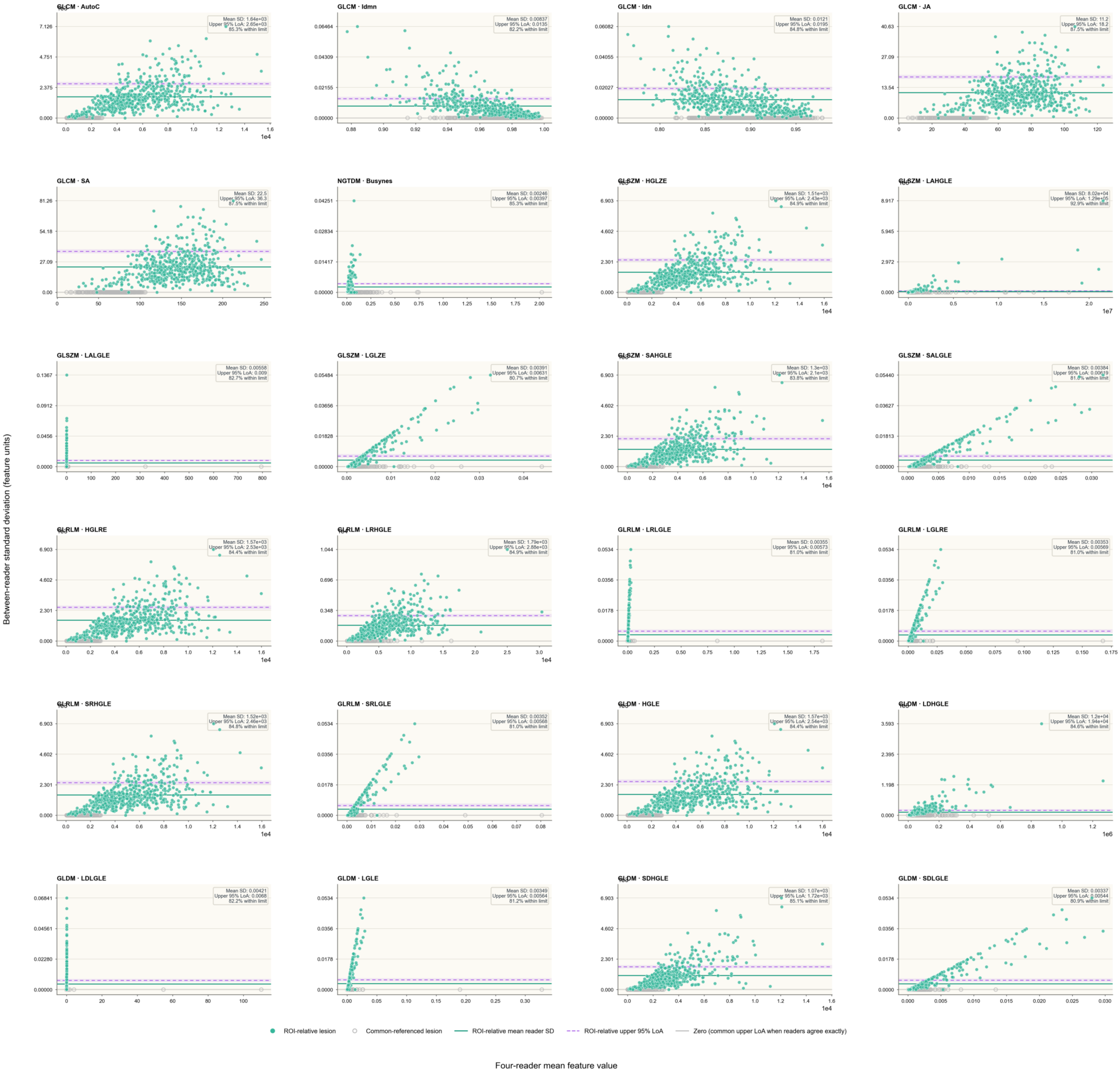



Supplementary Fig. S11 | Inter-reader measurement variability in wavelet-LLL CT radiomic features. Extended Bland–Altman plots showing the within-lesion standard deviation across four readers against the corresponding mean for 24 gray-level-index-sensitive radiomic features under ROI-relative (green) and common-reference (gray) discretization.

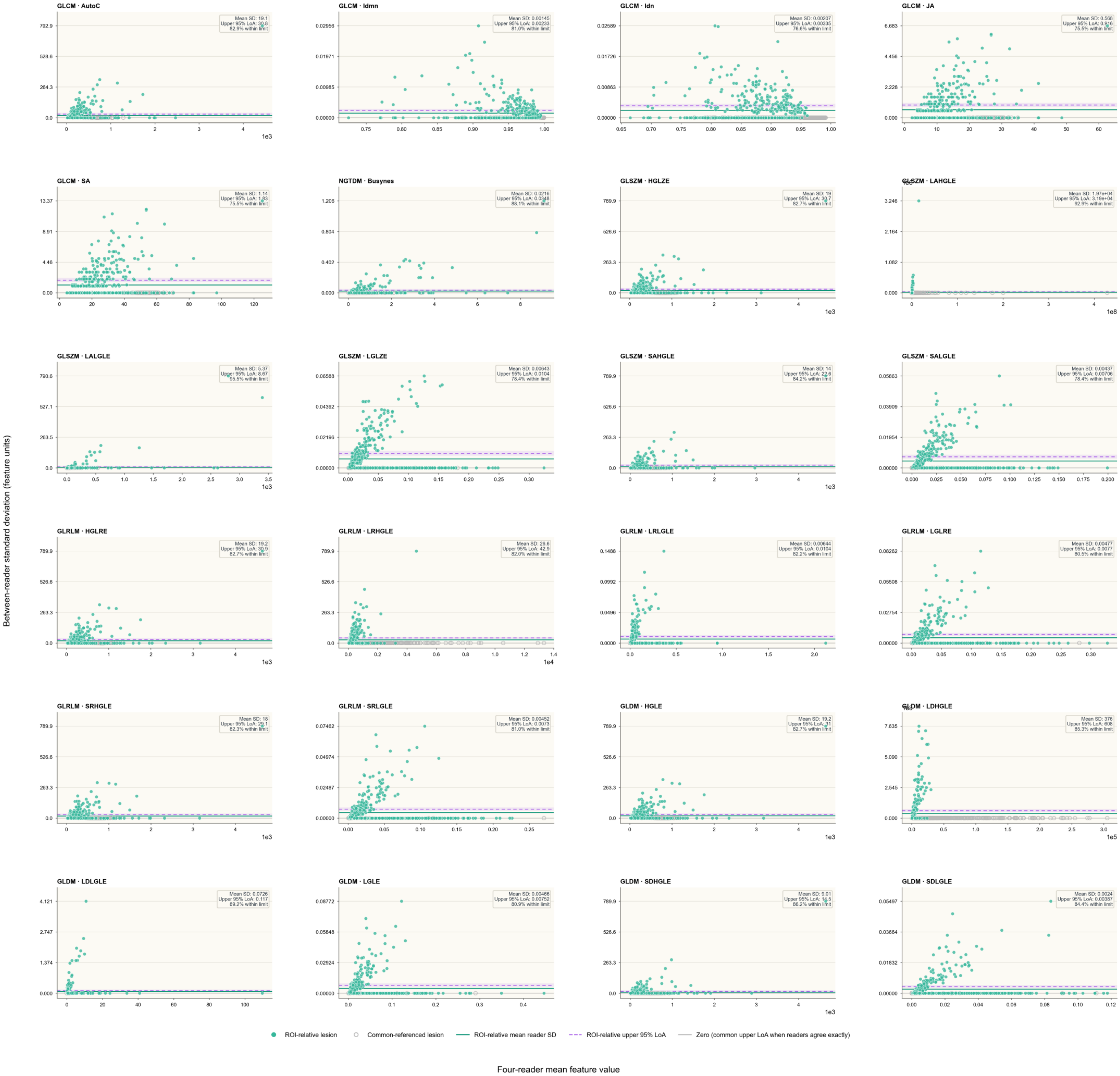


Supplementary Fig. S12 | Inter-reader measurement variability in wavelet-LLH CT radiomic features. Extended Bland–Altman plots showing the within-lesion standard deviation across four readers against the corresponding mean for 24 gray-level-index-sensitive radiomic features under ROI-relative (green) and common-reference (gray) discretization.

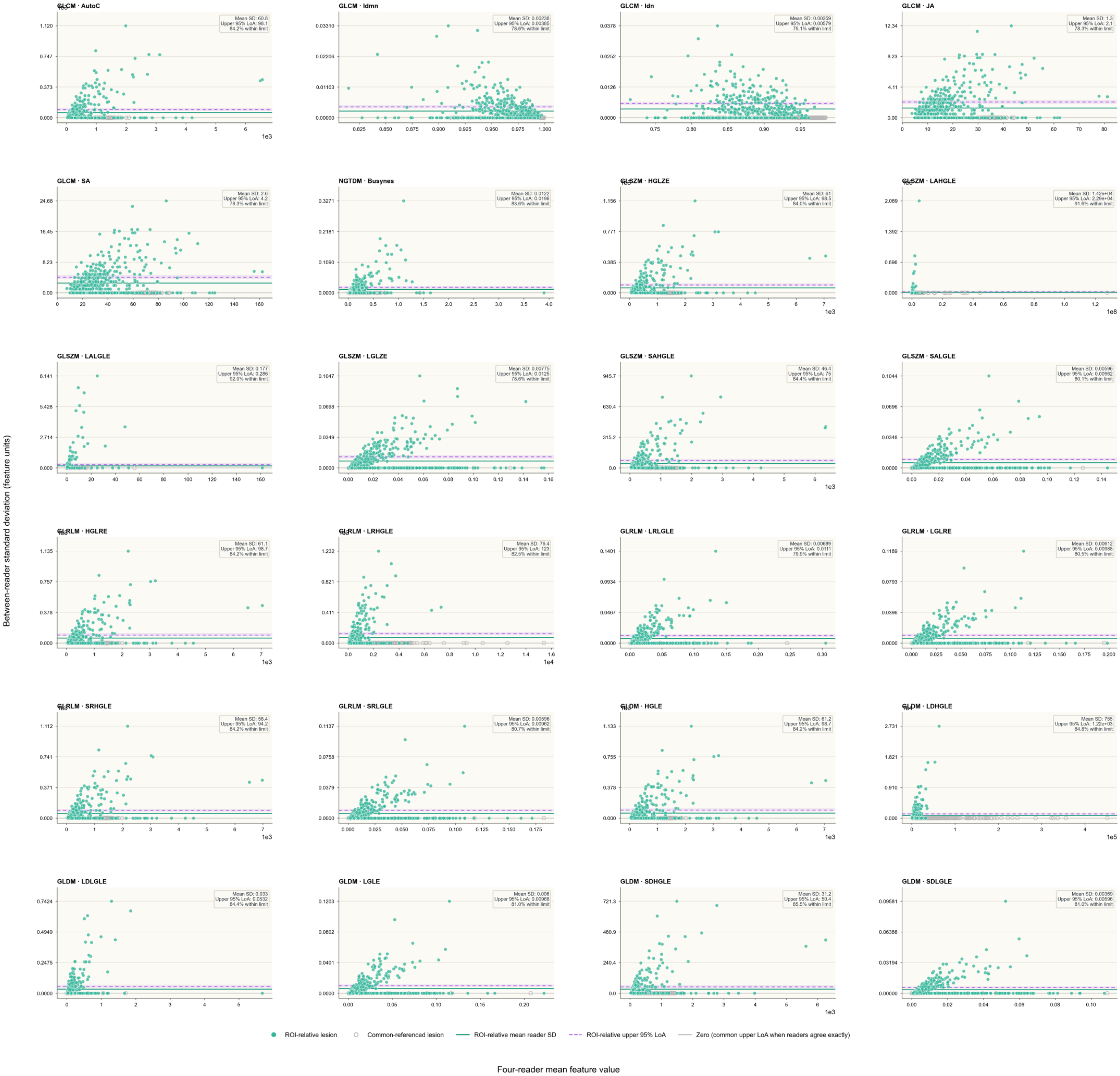



Supplementary Fig. S13 | Inter-reader measurement variability in wavelet-LHL CT radiomic features. Extended Bland–Altman plots showing the within-lesion standard deviation across four readers against the corresponding mean for 24 gray-level-index-sensitive radiomic features under ROI-relative (green) and common-reference (gray) discretization.

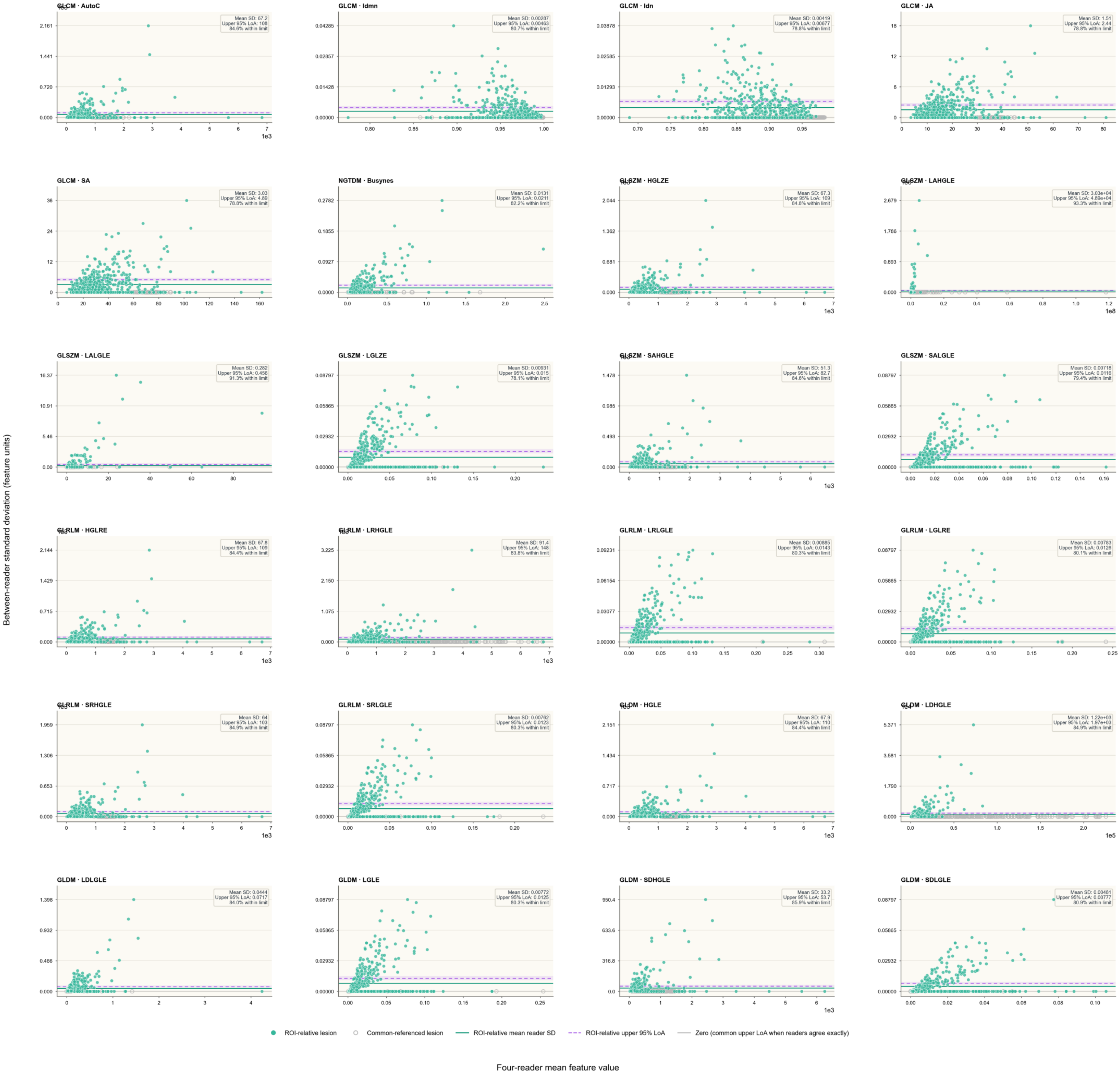


Supplementary Fig. S14 | Inter-reader measurement variability in wavelet-HLL CT radiomic features. Extended Bland–Altman plots showing the within-lesion standard deviation across four readers against the corresponding mean for 24 gray-level-index-sensitive radiomic features under ROI-relative (green) and common-reference (gray) discretization.

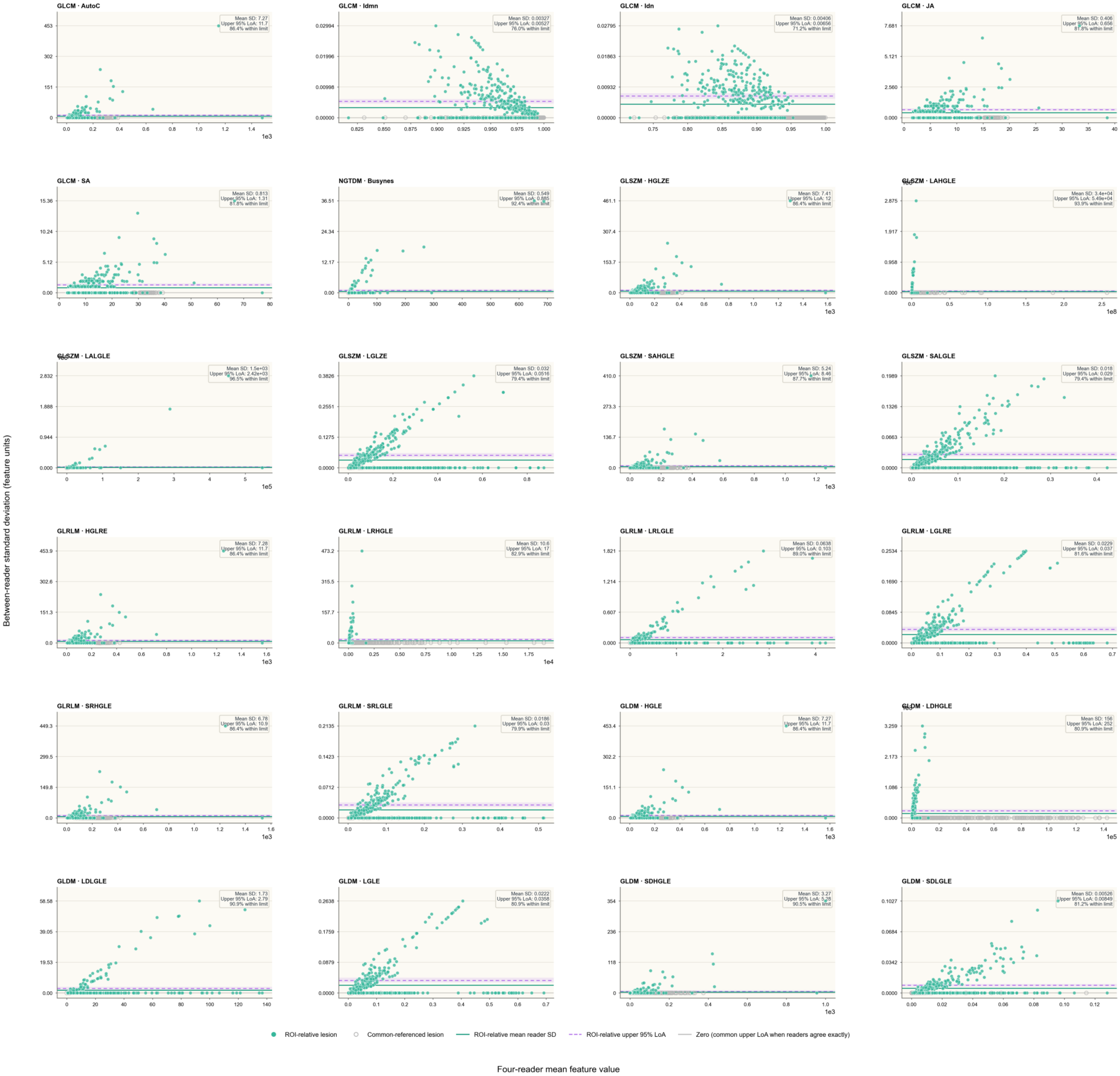


Supplementary Fig. S15 | Inter-reader measurement variability in wavelet-LHH CT radiomic features. Extended Bland–Altman plots showing the within-lesion standard deviation across four readers against the corresponding mean for 24 gray-level-index-sensitive radiomic features under ROI-relative (green) and common-reference (gray) discretization.

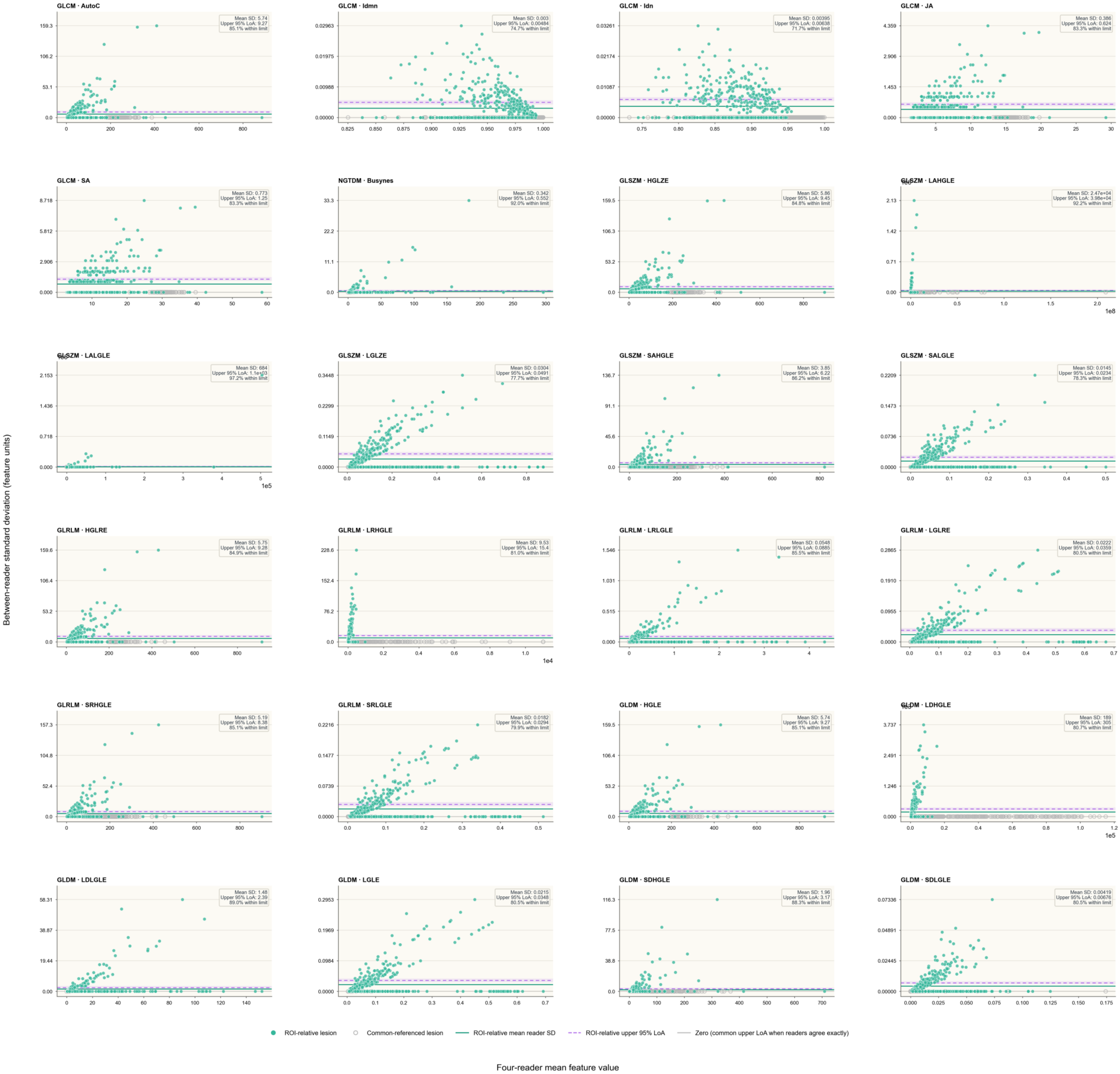



Supplementary Fig. S16 | Inter-reader measurement variability in wavelet-HLH CT radiomic features. Extended Bland–Altman plots showing the within-lesion standard deviation across four readers against the corresponding mean for 24 gray-level-index-sensitive radiomic features under ROI-relative (green) and common-reference (gray) discretization.

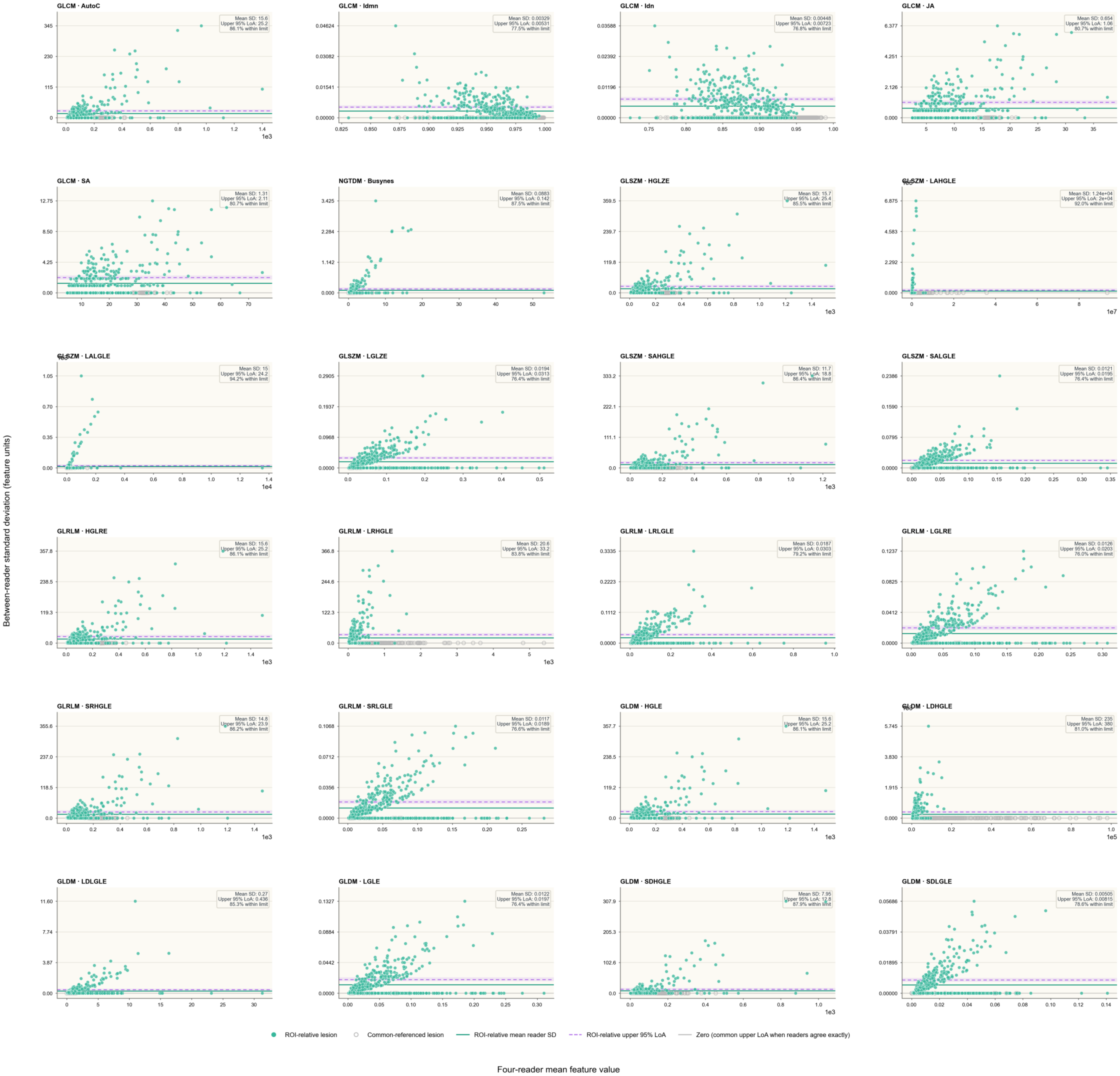


Supplementary Fig. S17 | Inter-reader measurement variability in wavelet-HHL CT radiomic features. Extended Bland–Altman plots showing the within-lesion standard deviation across four readers against the corresponding mean for 24 gray-level-index-sensitive radiomic features under ROI-relative (green) and common-reference (gray) discretization.

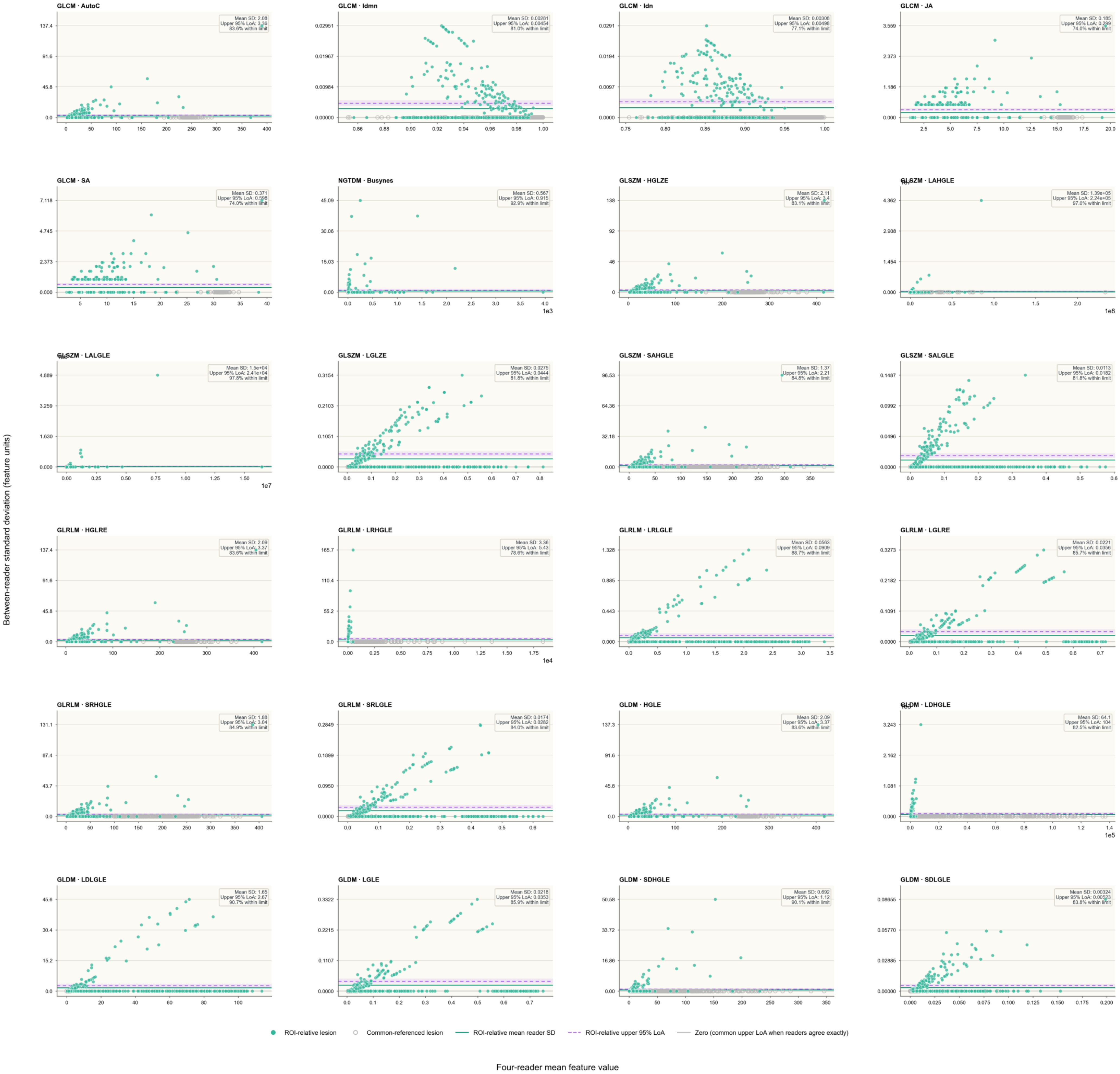


Supplementary Fig. S18 | Inter-reader measurement variability in wavelet-HHH CT radiomic features. Extended Bland–Altman plots showing the within-lesion standard deviation across four readers against the corresponding mean for 24 gray-level-index-sensitive radiomic features under ROI-relative (green) and common-reference (gray) discretization.

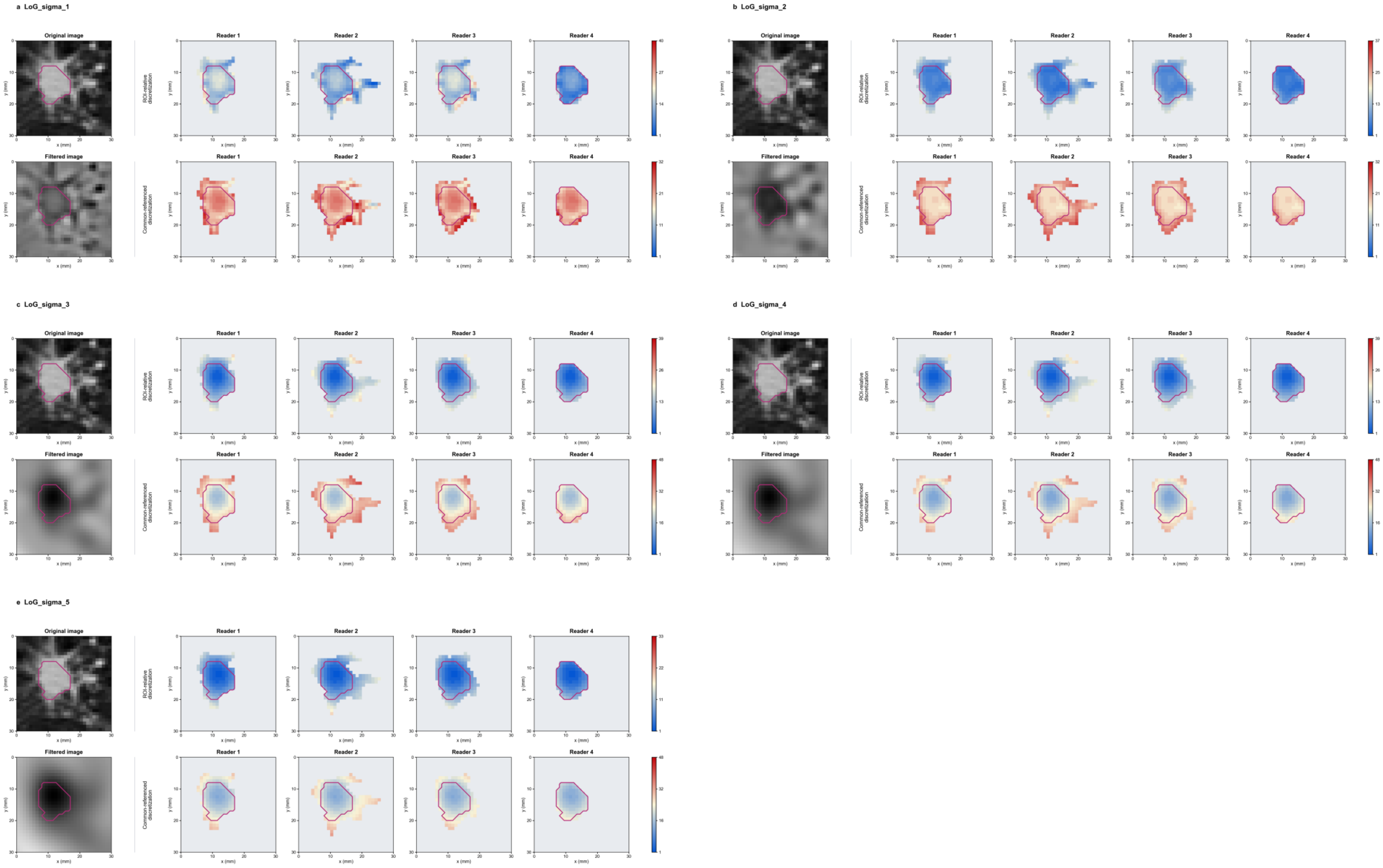


Supplementary Fig. S19 | Representative reader-specific gray-level index maps across five LoG-filtered image channels. a–e, Illustrative CT images and corresponding gray-level index maps for five Laplacian-of-Gaussian (LoG) filters ($\sigma$ = 1–5 mm). For each channel, maps derived from four reader-specific segmentations are shown under ROI-relative (upper row) and common-reference (lower row) discretization. The original and filtered CT images are provided for anatomical and image-filtering reference, respectively. Colors represent discretized gray-level indices, illustrating differences in reader-dependent indexing between the two strategies.

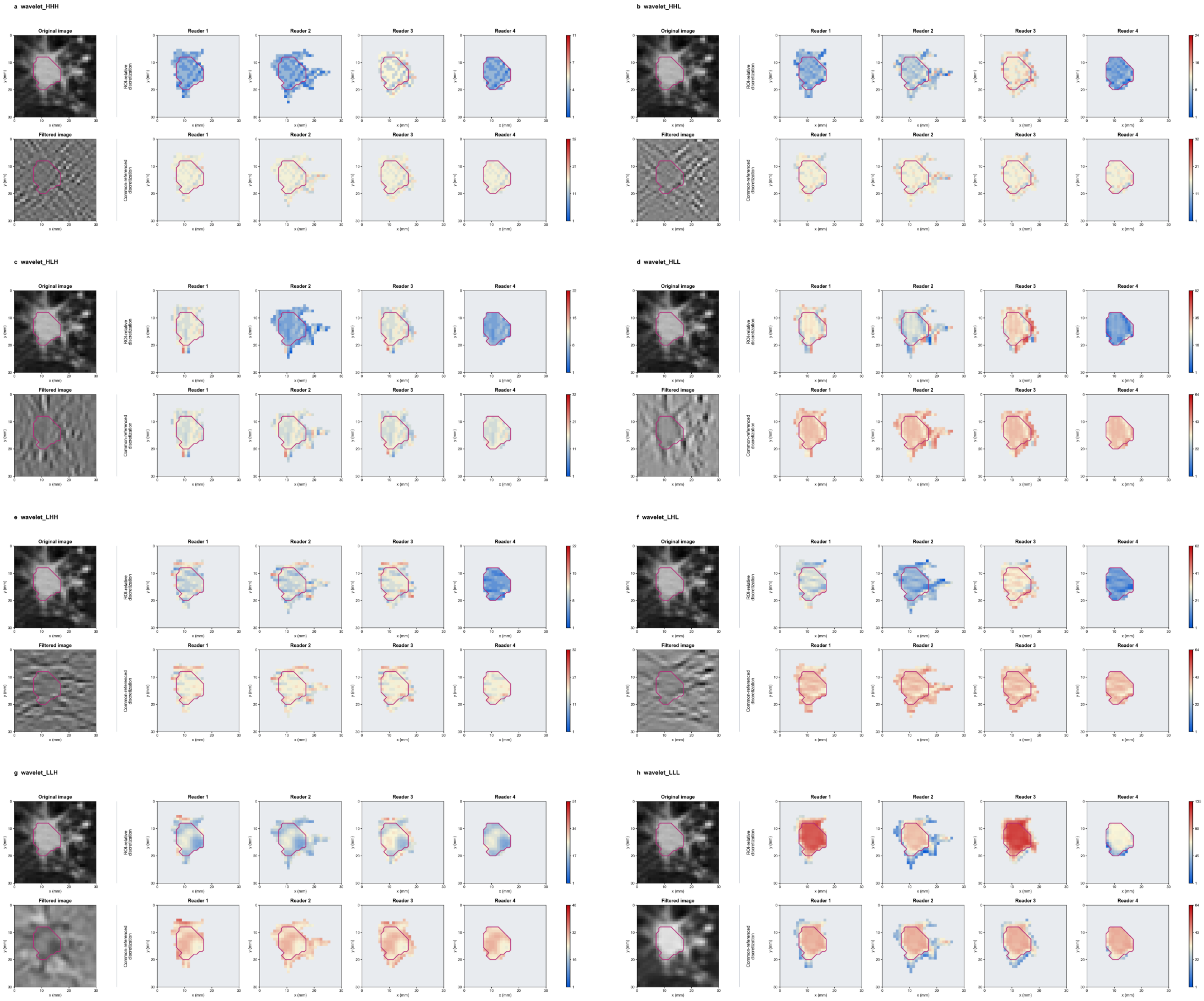


Supplementary Fig. S20 | Representative reader-specific gray-level index maps across eight wavelet-filtered image channels. a–h, Illustrative CT images and corresponding gray-level index maps for eight wavelet subbands (HHH, HHL, HLH, HLL, LHH, LHL, LLH and LLL). For each channel, maps derived from four reader-specific segmentations are shown under ROI-relative (upper row) and common-reference (lower row) discretization. The original and filtered CT images are provided for reference. Colors represent discretized gray-level indices, illustrating differences in reader-dependent indexing between the two strategies.

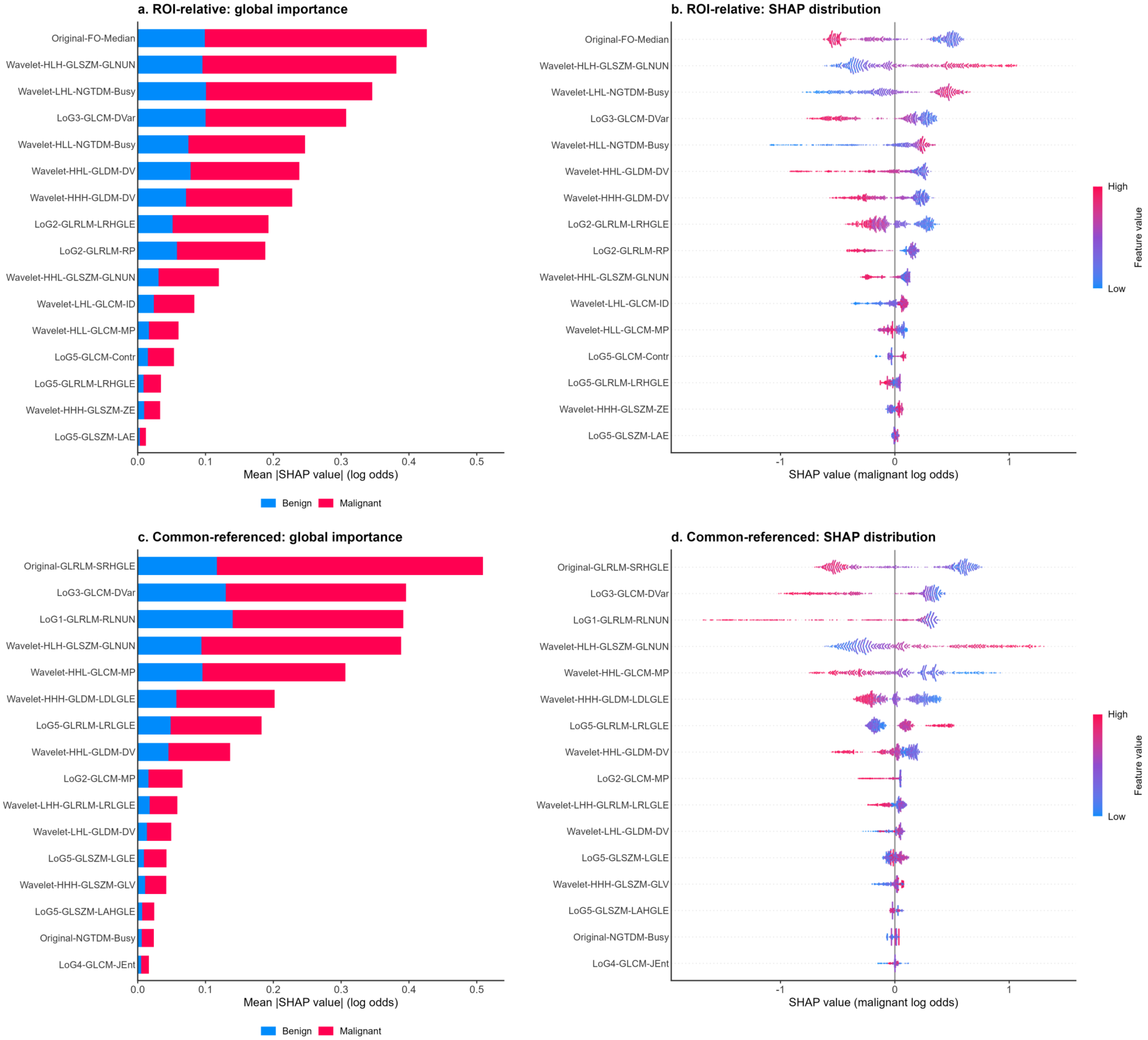



Supplementary Fig. S21 | SHAP-based interpretation of radiomic prediction models under two discretization strategies. a,c, Global feature importance for XGBoost models developed using ROI-relative (a) and common-reference (c) discretization, quantified by the mean absolute SHAP values. Blue and red segments represent contributions from benign and malignant nodules, respectively. b,d, SHAP summary plots showing the distribution and direction of individual feature contributions under ROI-relative (b) and common-reference (d) discretization. Each point represents one nodule, with colour indicating the corresponding feature value (blue, low; red, high). Positive SHAP values indicate increased predicted log-odds of malignancy, whereas negative values indicate decreased predicted log-odds. Features are ordered by their global importance. SHAP, SHapley Additive exPlanations.
