## Supplementarty Mehthods for "Beyond stability: gray-level referencing shapes radiomic comparability and generalizability"

### Eligibility criteria, cohort assembly, and outcome definitions of the five institutional cohorts

The five institutional surgical cohorts were assembled retrospectively from Zhejiang Cancer Hospital (ZJCH; February 2012 to June 2024) and four external hospitals (January 2013 to November 2025): the First Affiliated Hospital of Wenzhou Medical University, Tongde Hospital of Zhejiang Province, Hangzhou Hospital of Traditional Chinese Medicine, and Zhejiang Provincial Hospital of Traditional Chinese Medicine. Patients considered for inclusion were aged 18 years or older, had no history of pulmonary resection or malignancy, underwent preoperative noncontrast thin-section chest CT within one month before surgery, and had received no anticancer treatment before resection. Final eligibility also required an evaluable CT scan, a nodule measuring at least 3 mm, a postoperative lesion-level pathological diagnosis, and no multiple pulmonary lesions. The target nodule on CT was matched to the resected lesion using the pathology record; benign or malignant status was determined from the final postoperative diagnosis.

At ZJCH, benign surgical cases meeting the initial criteria during the collection period were identified first. Malignant cases meeting the same criteria during that period were then randomly selected at a target ratio of three malignant cases per benign case, yielding 817 benign and 2,451 malignant patients before final exclusions. Patients were excluded for poor CT image quality ($n = 15$), nodules smaller than 3 mm ($n = 4$), unavailable lesion-level diagnoses ($n = 46$), or multiple pulmonary lesions ($n = 41$). The final ZJCH cohort comprised 3,162 patients (809 benign and 2,353 malignant). Patients were randomly allocated in a malignancy-stratified 7:3 ratio to the training set ($n = 2,213$; 566 benign and 1,647 malignant) or the internal test set ($n = 949$; 243 benign and 706 malignant).

The four external hospitals contributed 861 initially identified surgical patients. After excluding 43 patients for poor CT image quality ($n = 3$), nodules smaller than 3 mm ($n = 1$), unavailable lesion-level diagnoses ($n = 12$), or multiple pulmonary lesions ($n = 27$), 818 patients remained, including 130 with benign and 688 with malignant nodules. The same postoperative pathology-based outcome definition was applied at each hospital, and each hospital constituted a separate external validation cohort.

### Channel-specific calibration for filtered images

For LoG- and wavelet-filtered images, discretization parameters were calibrated separately for each image channel using the ZJCH training cohort. Histograms of filtered-image values were constructed using 65,536 bins, with equal weighting assigned to each ROI to prevent larger lesions from dominating the distribution. The 0.1st and 99.9th percentiles (P0.1 and P99.9) defined the central value range for each channel.

The total number of discretization bins (K) was determined by the span between P0.1 and P99.9: 32 bins for spans below 1,000, 48 for spans between 1,000 and 2,000, and 64 for spans above 2,000. One bin was reserved at each end of the distribution, while the remaining $K - 2$ bins uniformly covered the central range. Values below P0.1 and above P99.9 were assigned to bins 1 and K, respectively, without excluding any voxels. This approach was designed to preserve potentially meaningful extreme values within dedicated tail bins while limiting the influence of outliers on the discretization scale. All calibration parameters were subsequently fixed and applied consistently across cohorts.
