## Supplementarty Table S1 for "Beyond stability: gray-level referencing shapes radiomic comparability and generalizability"

### Table S1 Mathematical definitions of all radiomic texture features

| Family | Distribution | Feature name | Abbr | Formula |
|---|---|---|---|---|
| **GLSZM_** 16 Features | Size-based features (P(s)) | Small Area Emphasis | SAE | $SAE = \frac{\sum_{i=1}^{N_g} \sum_{j=1}^{N_s} \frac{P(i,j)}{j^2}}{N_z}$ |
| | | Large Area Emphasis | LAE | $LAE = \frac{\sum_{i=1}^{N_g} \sum_{j=1}^{N_s} P(i,j) j^2}{N_z}$ |
| | | Zone Percentage | ZP | $ZP = \frac{N_z}{N_p}$ |
| | | Zone Variance | ZV | $ZV = \sum_{i=1}^{N_g} \sum_{j=1}^{N_s} p(i,j)(j - \mu)^2$ |
| | | Size-Zone Non-Uniformity | SZN | $SZN = \frac{\sum_{j=1}^{N_s} \left( \sum_{i=1}^{N_g} P(i,j) \right)^2}{N_z}$ |
| | | Size-Zone Non-Uniformity Normalized | SZNN | $SZNN = \frac{\sum_{j=1}^{N_s} \left( \sum_{i=1}^{N_g} P(i,j) \right)^2}{N_z^2}$ |
| | Gray-level-based features (P(g)) | Gray Level Non-Uniformity | GLN | $GLN = \frac{\sum_{i=1}^{N_g} \left( \sum_{j=1}^{N_s} P(i,j) \right)^2}{N_z}$ |
| | | Gray Level Non-Uniformity Normalized | GLNN | $GLNN = \frac{\sum_{i=1}^{N_g} \left( \sum_{j=1}^{N_s} P(i,j) \right)^2}{N_z^2}$ |
| | | Gray Level Variance | GLV | $GLV = \sum_{i=1}^{N_g} \sum_{j=1}^{N_s} P(i,j)(i - \mu)^2$ |
| | | Low Gray Level Zone Emphasis | LGLZE | $LGLZE = \frac{\sum_{i=1}^{N_g} \sum_{j=1}^{N_s} \frac{P(i,j)}{i^2}}{N_z}$ |
| | | High Gray Level Zone Emphasis | HGLZE | $HGLZE = \frac{\sum_{i=1}^{N_g} \sum_{j=1}^{N_s} P(i,j) i^2}{N_z}$ |
| | Joint size–gray-level features (P(g,s)) | Small Area Low Gray Level Emphasis | SALGLE | $SALGLE = \frac{\sum_{i=1}^{N_g} \sum_{j=1}^{N_s} \frac{P(i,j)}{i^2 j^2}}{N_z}$ |
| | | Small Area High Gray Level Emphasis | SAHGLE | $SAHGLE = \frac{\sum_{i=1}^{N_g} \sum_{j=1}^{N_s} \frac{P(i,j) i^2}{j^2}}{N_z}$ |
| | | Large Area Low Gray Level Emphasis | LALGLE | $LALGLE = \frac{\sum_{i=1}^{N_g} \sum_{j=1}^{N_s} \frac{P(i,j) j^2}{i^2}}{N_z}$ |

| | | | | |
|---|---|---|---|---|
| | | Large Area High Gray Level Emphasis | LAHGLE | $LAHGLE = \frac{\sum_{i=1}^{N_g} \sum_{j=1}^{N_s} P(i,j) i^2 j^2}{N_z}$ |
| | | Zone Entropy | ZE | $ZE = -\sum_{i=1}^{N_g} \sum_{j=1}^{N_s} P(i,j) \log_2(p(i,j) + \varepsilon)$ |
| **GLRLM_** 16 Features | Run length-based features (P(r)) | Short Run Emphasis | SRE | $SRE = \frac{\sum_{i=1}^{N_g} \sum_{j=1}^{N_r} \frac{P(i,j \vert \theta)}{j^2}}{N_r(\theta)}$ |
| | | Long Run Emphasis | LRE | $LRE = \frac{\sum_{i=1}^{N_g} \sum_{j=1}^{N_r} P(i,j \vert \theta) j^2}{N_r(\theta)}$ |
| | | Run Percentage | RP | $RP = \frac{N_r(\theta)}{N_p}$ |
| | | Run Variance | RV | $RV = \sum_{i=1}^{N_g} \sum_{j=1}^{N_r} p(i,j \vert \theta)(j - \mu)^2$ |
| | | Run Length Non-Uniformity | RLN | $RLN = \frac{\sum_{j=1}^{N_r} \left( \sum_{i=1}^{N_g} P(i,j \vert \theta) \right)^2}{N_r(\theta)}$ |
| | | Run Length Non-Uniformity Normalized | RLNN | $RLNN = \frac{\sum_{j=1}^{N_r} \left( \sum_{i=1}^{N_g} P(i,j \vert \theta) \right)^2}{N_r(\theta)^2}$ |
| | Gray-level-based features (P(g)) | Gray Level Non-Uniformity | GLN | $GLN = \frac{\sum_{i=1}^{N_g} \left( \sum_{j=1}^{N_r} P(i,j \vert \theta) \right)^2}{N_r(\theta)}$ |
| | | Gray Level Non-Uniformity Normalized | GLNN | $GLNN = \frac{\sum_{i=1}^{N_g} \left( \sum_{j=1}^{N_r} P(i,j \vert \theta) \right)^2}{N_r(\theta)^2}$ |
| | | Gray Level Variance | GLV | $GLV = \sum_{i=1}^{N_g} \sum_{j=1}^{N_r} p(i,j \vert \theta)(i - \mu)^2$ |
| | | Low Gray Level Run Emphasis | LGLRE | $LGLRE = \frac{\sum_{i=1}^{N_g} \sum_{j=1}^{N_r} \frac{P(i,j \vert \theta)}{i^2}}{N_r(\theta)}$ |
| | | High Gray Level Run Emphasis | HGLRE | $HGLRE = \frac{\sum_{i=1}^{N_g} \sum_{j=1}^{N_r} P(i,j \vert \theta) i^2}{N_r(\theta)}$ |
| | Joint run-length–gray-level features (P(g,r)) | Short Run Low Gray Level Emphasis | SRLGLE | $SRLGLE = \frac{\sum_{i=1}^{N_g} \sum_{j=1}^{N_r} \frac{P(i,j \vert \theta)}{i^2 j^2}}{N_r(\theta)}$ |
| | | Short Run High Gray Level Emphasis | SRHGLE | $SRHGLE = \frac{\sum_{i=1}^{N_g} \sum_{j=1}^{N_r} \frac{P(i,j \vert \theta) i^2}{j^2}}{N_r(\theta)}$ |

| | | | | |
|---|---|---|---|---|
| | | Long Run Low Gray Level Emphasis | LRLGLE | $LRLGLRE = \frac{\sum_{i=1}^{N_g} \sum_{j=1}^{N_r} \frac{P(i,j\vert\theta) j^2}{i^2}}{N_r(\theta)}$ |
| | | Long Run High Gray Level Emphasis | LRHGLE | $LRHGLRE = \frac{\sum_{i=1}^{N_g} \sum_{j=1}^{N_r} P(i,j\vert\theta) i^2 j^2}{N_r(\theta)}$ |
| | | Run Emtropy | RE | $RE = -\sum_{i=1}^{N_g} \sum_{j=1}^{N_s} P(i,j\vert\theta) \log_2(p(i,j\vert\theta) + \varepsilon)$ |
| **GLDM**_14 Features | Dependence-based features (P(d)) | Small Dependence Emphasis | SDE | $SDE = \frac{\sum_{i=1}^{N_g} \sum_{j=1}^{N_d} \frac{P(i,j)}{j^2}}{N_z}$ |
| | | Large Dependence Emphasis | LDE | $LDE = \frac{\sum_{i=1}^{N_g} \sum_{j=1}^{N_d} P(i,j) j^2}{N_z}$ |
| | | Dependence Percentage | DP (DEPRECATED) | |
| | | Dependence Variance | DV | $DV = \sum_{i=1}^{N_g} \sum_{j=1}^{N_d} p(i,j)(j-\mu)^2$ ,where $\mu = \sum_{i=1}^{N_g} \sum_{j=1}^{N_d} jp(i,j)$ |
| | | Dependence Non-Uniformity | DN | $DN = \frac{\sum_{j=1}^{N_d} \left(\sum_{i=1}^{N_d} P(i,j)\right)^2}{N_z}$ |
| | | Dependence Non-Uniformity Normalized | DNN | $DNN = \frac{\sum_{j=1}^{N_d} \left(\sum_{i=1}^{N_d} P(i,j)\right)^2}{N_z^2}$ |
| | Gray-level-based features (P(g)) | Gray Level Non-Uniformity | GLN | $GLN = \frac{\sum_{i=1}^{N_g} \left(\sum_{j=1}^{N_d} P(i,j)\right)^2}{N_z}$ |
| | | Gray Level Non-Uniformity Normalized | GLNN (DEPRECATED) | |
| | | Gray Level Variance | GLV | $GLV = \sum_{i=1}^{N_g} \sum_{j=1}^{N_d} p(i,j)(i-\mu)^2$ ,where $\mu = \sum_{i=1}^{N_g} \sum_{j=1}^{N_d} ip(i,j)$ |

| | | | | |
|---|---|---|---|---|
| | | Low Gray Level Emphasis | LGLE | $LGLE = \frac{\sum_{i=1}^{N_g}\sum_{j=1}^{N_d}\frac{P(i,j)}{i^2}}{N_z}$ |
| | | High Gray Level Emphasis | HGLE | $HGLE = \frac{\sum_{i=1}^{N_g}\sum_{j=1}^{N_d}P(i,j)i^2}{N_z}$ |
| | Joint dependence–gray-level features (P(g,d)) | Small Dependence Low Gray Level Emphasis | SDLGLE | $SDLGLE = \frac{\sum_{i=1}^{N_g}\sum_{j=1}^{N_d}\frac{P(i,j)}{i^2j^2}}{N_z}$ |
| | | Small Dependence High Gray Level Emphasis | SDHGLE | $SDHGLE = \frac{\sum_{i=1}^{N_g}\sum_{j=1}^{N_d}\frac{P(i,j)i^2}{j^2}}{N_z}$ |
| | | Large Dependence Low Gray Level Emphasis | LDLGLE | $LDLGLE = \frac{\sum_{i=1}^{N_g}\sum_{j=1}^{N_d}\frac{P(i,j)j^2}{i^2}}{N_z}$ |
| | | Large Dependence High Gray Level Emphasis | LDHGLE | $LDHGLE = \frac{\sum_{i=1}^{N_g}\sum_{j=1}^{N_d}P(i,j)i^2j^2}{N_z}$ |
| | | Dependence Entropy | DE | $DE = -\sum_{i=1}^{N_g}\sum_{j=1}^{N_d}P(i,j)\log_2(p(i,j)+\varepsilon)$ |
| NGTDM_5 Features | Not applicable | Coarseness | Coars | $Coars = \frac{1}{\sum_{i=1}^{N_g}p_is_i}$ |
| | | Contrast | Contr | $Contr = \left(\frac{1}{N_{g,p}(N_{g,p}-1)}\sum_{i=1}^{N_g}\sum_{j=1}^{N_g}p_ip_j(i-j)^2\right)\left(\frac{1}{N_{v,p}}\sum_{i=1}^{N_g}s_i\right)$ |
| | | Busyness | Busy | $Busy = \frac{\sum_{i=1}^{N_g}p_is_i}{\sum_{i=1}^{N_g}\sum_{j=1}^{N_g}\lvert ip_i-jp_j\rvert}$ |
| | | Complexity | Comp | $Comp = \frac{1}{N_{v,p}}\sum_{i=1}^{N_g}\sum_{j=1}^{N_g}\lvert i-j\rvert\frac{p_is_i+p_js_j}{p_i+p_j}$ |
| | | Strength | Stren | $Stren = \frac{\sum_{i=1}^{N_g}\sum_{j=1}^{N_g}(p_i+p_j)(i-j)^2}{\sum_{i=1}^{N_g}s_i}$ |
| GLCM_24Features | Not applicable | Autocorrelation | Autocor | $Autocor = \sum_{i=1}^{N_g}\sum_{j=1}^{N_g}p(i,j)ij$ |
| | | Joint Average | JA | $JA = \mu_x = \sum_{i=1}^{N_g}\sum_{j=1}^{N_g}p(i,j)i$ |

| | | | | |
|---|---|---|---|---|
| | | Cluster Prominence | CP | $CP = \sum_{i=1}^{N_g} \sum_{j=1}^{N_g} (i + j - \mu_x - \mu_y)^4 p(i,j)$ |
| | | Cluster Shade | CS | $CS = \sum_{i=1}^{N_g} \sum_{j=1}^{N_g} (i + j - \mu_x - \mu_y)^3 p(i,j)$ |
| | | Cluster Tendency | CT | $CT = \sum_{i=1}^{N_g} \sum_{j=1}^{N_g} (i + j - \mu_x - \mu_y)^2 p(i,j)$ |
| | | Contrast | Contr | $Contr = \sum_{i=1}^{N_g} \sum_{j=1}^{N_g} (i - j)^2 p(i,j)$ |
| | | Correlation | Corre | $Corre = \frac{\sum_{i=1}^{N_g} \sum_{j=1}^{N_g} p(i,j)ij - \mu_x \mu_y}{\sigma_x(i) \sigma_y(j)}$ |
| | | Difference Average | DA | $DA = \sum_{k=0}^{N_g-1} k p_{x-y}(k)$ |
| | | Difference Entropy | DE | $DE = \sum_{k=0}^{N_g-1} p_{x-y}(k) \log_2 \left( p_{x-y}(k) + \varepsilon \right)$ |
| | | Difference Variance | DV | $DV = \sum_{k=0}^{N_g-1} (k - DA)^2 p_{x-y}(k)$ |
| | | Joint Energy | JEne | $JEne = \sum_{i=1}^{N_g} \sum_{j=1}^{N_g} (p(i,j))^2$ |
| | | Joint Entropy | JEnt | $JEnt = - \sum_{i=1}^{N_g} \sum_{j=1}^{N_g} p(i,j) \log_2 (p(i,j) + \varepsilon)$ |
| | | Informational Measure of Correlation | IMC 1 | $IMC1 = \frac{HXY - HXY1}{\max\{HX, HY\}}$<br>$I(i,j) = \sum_{i=1}^{N_g} \sum_{j=1}^{N_g} p(i,j) \log_2 \left( \frac{p(i,j)}{p_x(i) p_y(j)} \right) =$<br>$\sum_{i=1}^{N_g} \sum_{j=1}^{N_g} p(i,j) \big( \log_2 (p(i,j)) -$<br>$\log_2 \big( p_x(i) p_y(j) \big) \big) =$<br>$\sum_{i=1}^{N_g} \sum_{j=1}^{N_g} p(i,j) \log_2 (p(i,j)) -$<br>$\sum_{i=1}^{N_g} \sum_{j=1}^{N_g} p(i,j) \log_2 \left( p_x(i) p_y(j) \right) =$<br>$-HXY + HXY1$ |
| | | Informational Measure of Correlation | IMC 2 | $IMC2 = \sqrt{1 - e^{-2(HXY2 - HXY)}}$ |
| | | Inverse Difference Moment | IDM | $IDM = \sum_{k=0}^{N_g-1} \frac{p_{x-y}(k)}{1 + k^2}$ |
| | | Maximal Correlation Coefficient | MCC | $MCC = \sqrt{\text{second largest eigenvalue of } Q}$<br>$Q(i,j) = \sum_{k=0}^{N_g} \frac{p(i,k) p(j,k)}{p_x(i) p_y(k)}$ |

| | | | | |
| --- | --- | --- | --- | --- |
| | | Inverse Difference Moment Normalized | IDMN | $IDMN = \sum_{k=0}^{N_g-1} \frac{p_{x-y}(k)}{1+\left(\frac{k^2}{N_g^2}\right)}$ |
| | | Inverse Difference | ID | $ID = \sum_{k=0}^{N_g-1} \frac{p_{x-y}(k)}{1+k}$ |
| | | Inverse Difference Normalized | IDN | $IDN = \sum_{k=0}^{N_g-1} \frac{p_{x-y}(k)}{1+\left(\frac{k}{N_g}\right)}$ |
| | | Inverse Variance | IV | $IV = \sum_{k=1}^{N_g-1} \frac{p_{x-y}(k)}{k^2}$ |
| | | Maximum Probability | MP | $MP = \max(p(i,j))$ |
| | | Sum Average | SA | $SA = \sum_{k=2}^{2N_g} p_{x+y}(k)k$ |
| | | Sum Entropy | SE | $SE = \sum_{k=2}^{2N_g} p_{x+y}(k) \log_2\left(p_{x+y}(k) + \varepsilon\right)$ |
| | | Sum of Squares | SS | $SS = \sum_{i=1}^{N_g} \sum_{j=1}^{N_g} (i - \mu_x)^2 p(i,j)$ |
